# From high-resolution air pollution to community health and mitigation prioritization: A source-to-health framework using mobile monitoring data

**DOI:** 10.64898/2026.12.02.26369515

**Authors:** Ningrui Liu, Timothy Larson, Edmund Seto, Elena Austin, Raya Salter, Max Shron, Magali Blanco

## Abstract

Mobile monitoring has been increasingly used for high-resolution air pollution exposure mapping, yet few studies have translated these measurements into quantitative health impacts and source-specific mitigation benefits. This study develops an integrated source-to-health decision-support framework linking exposure assessment, health risk assessment, source apportionment, and quantitative evaluation of mitigation strategies. The framework was demonstrated using a one-year multipollutant mobile monitoring campaign across 70 census tracts in Westchester County, New York. The median temporally weighted annual average PM_2.5_ and NO_2_ concentrations were 6.8 μg/m^3^ (range: 5.8-8.2 μg/m^3^) and 9.6 ppb (range: 5.5-15.3 ppb). Health risk assessment further estimated 71.0 and 46.9 attributable all-cause deaths per 100,000 adults, respectively. To reduce this burden, we identified sources through non-negative matrix factorization, with traffic contributing 25%-55% of PM_2.5_ and 60%-90% of NO_2_ exposure. Health benefits were evaluated for two traffic-related mitigation strategies, including vehicle electrification and low emission zones. Targeting diesel vehicles yielded substantially greater health benefits than gasoline vehicles. A 20% replacement of diesel vehicles was estimated to prevent 3.4 PM_2.5_-related and 5.0 NO_2_-related deaths per 100,000, yielding 4.8% and 10.7% reduction in the attributable mortality burden, respectively. This proposed framework provides a transferable approach for prioritizing mitigation strategies and advancing air quality management.

**TOC Art:** 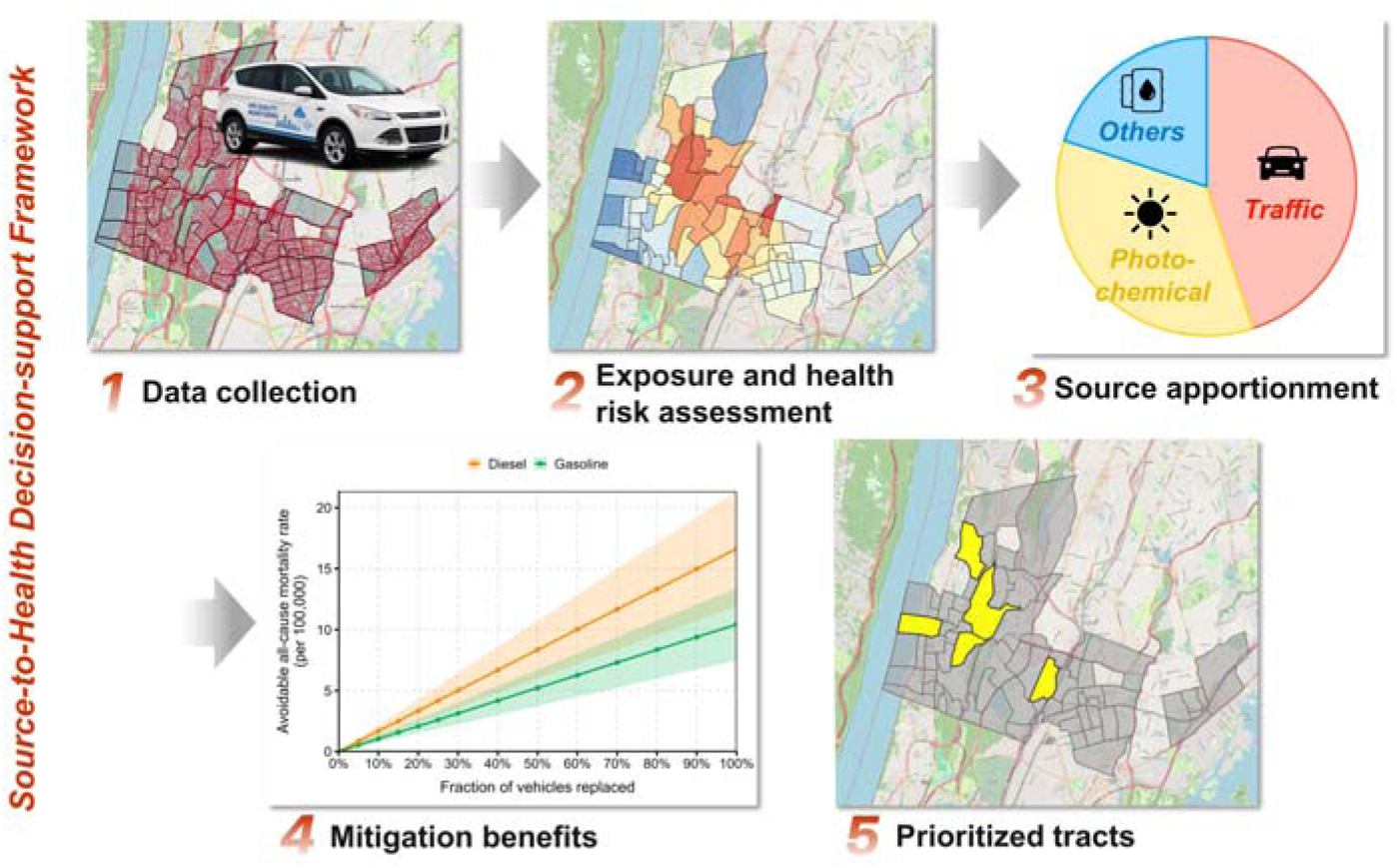

## 1 Introduction

Air pollutants, such as fine particulate matter (PM_2.5_) and nitrogen dioxide (NO_2_), are associated with many adverse health outcomes, including all-cause mortality, cardiovascular diseases, respiratory diseases, and lung cancer. ^1–4^ The Global Burden of Disease Study reported that air pollution was the third leading risk factor globally in 2023, accounting for 8.3% of total disability-adjusted life years (DALYs). ^5^ Air pollution also exhibits substantial intraurban spatial heterogeneity, leading to within-city exposure disparities and disproportionately affecting disadvantaged communities. ^6, 7^ Therefore, high-resolution air pollution exposure mapping is essential for advancing environmental justice, as it can help quantify the fine-scale health risks and inform targeted mitigation strategies for policymakers.

Various air pollution monitoring and modeling approaches have been adopted to characterize air pollution exposure. Although near-roadway monitoring sites are required for highly populated Core-Based Statistic Areas, regulatory monitoring stations, such as those operated by the U.S. Environmental Protection Agency (EPA), are usually intentionally located away from emission sources to represent the regional or urban background air pollution levels. ^8^ In contrast, many disadvantaged communities are located adjacent to major emission sources, including highways, freight corridors, and industrial areas. ^9–11^ Moreover, regulatory monitoring networks are spatially sparse, limiting their ability to fully capture high-resolution spatial variability in air pollution exposure within a community. ^12^ Recently, increasing attention has been given to dense low-cost sensor networks, which can fill the spatial gaps in regulatory monitoring. ^13–17^ Although crowdsourced low-cost sensors can substantially increase monitoring density, their deployment is often participant-driven rather than based on systematic monitoring design, leading to uneven spatial distribution and limited spatial representativeness across different land use types, socioeconomic groups, and emission environments. ^18, 19^ In addition, unlike regulatory monitoring, current low-cost sensors can only measure a limited range of pollutants, primarily PM_2.5_, due to existing technical constraints. Besides the aforementioned monitoring approaches, researchers have also integrated observational data with various modeling techniques to generate spatially continuous air pollution exposure surfaces. ^20–24^ However, coarse model grids and emission inventories for chemical transport models (CTMs), as well as the sparse distribution of regulatory monitoring stations for land use regression (LUR) and machine learning (ML) models limit their abilities to resolve community-level spatial variations in air pollution exposure. Additionally, these model-based approaches often exhibit spatial smoothing behavior, due to grid averaging, spatial regularization, or unresolved sub-grid physical processes, potentially attenuating high-resolution hotspot exposures that are particularly relevant for disadvantaged communities and environmental justice assessments.

Over the past decade, mobile monitoring campaigns have been increasingly applied for fine-spatial-resolution air pollution exposure mapping. ^25–36^ In these studies, researchers drive vehicles equipped with instruments through fixed routes across the urban area to repeatedly measure the concentrations of multiple air pollutants. Compared with the aforementioned approaches, mobile monitoring can provide substantially higher spatial resolution while simultaneously measuring a broader range of pollutants than most low-cost sensor networks. ^12, 31^ The high spatial resolution and multipollutant data structure are particularly valuable for characterizing the exposure disparities as well as identifying major pollution sources within disadvantaged communities with appropriate study design. Mobile monitoring studies have primarily focused on generating high-resolution air pollution exposure maps, while only a few have further linked the exposure estimates to health risk assessment or identification of key sources, ^37–41^ which could offer important insights into targeted source-specific interventions for vulnerable populations and communities. A few studies have integrated health risk assessment with source apportionment to provide qualitative arguments for prioritizing certain interventions. ^42–44^ However, they have not quantitatively estimated the health benefits of specific mitigation strategies. In practice, policymakers may be interested in comparing mitigation scenarios to compare overall health benefits and specifically comparing impacts across space and demographic distributions. Therefore, rich spatiotemporal information in mobile monitoring data is a promising source of information to support health and policy decisions. Moreover, appropriate tract-level aggregation of high-resolution mobile monitoring is critical for environmental justice applications, because health and sociodemographic data are commonly available at the census tract or coarser spatial scales, where many environmental health analyses and public health interventions are conducted. Nevertheless, previous mobile monitoring studies have not systematically compared different spatial aggregation approaches for translating high-resolution, short-term mobile monitoring measurements into community-scale long-term average exposure estimates for health risk evaluation.

To address these research gaps, this study develops a source-to-health decision-support framework using a fine-scale, long-term multipollutant mobile monitoring campaign to evaluate spatial disparities in exposures and air-pollution-related health risks, and prioritize high-impact mitigation strategies for disadvantaged communities. Using a year-long mobile monitoring campaign in southern Westchester County, New York as an example, we aimed to (1) obtain tract-level annual average exposure estimates for selected air pollutants, (2) quantify tract-level health burdens and disparities across tracts, (3) identify major pollution sources in the focused disadvantaged communities, and (4) evaluate the health benefits of source-based mitigation strategies for prioritization.

## 2 Methods

Our integrated analytic framework consists of four steps (**Figure 1**): (1) air pollution data collection through a long-term mobile monitoring campaign, (2) estimation of annual average exposure, (3) health risk assessment, and (4) evaluation of health benefits under mitigation strategies targeting prioritized sources.

**Figure 1.**
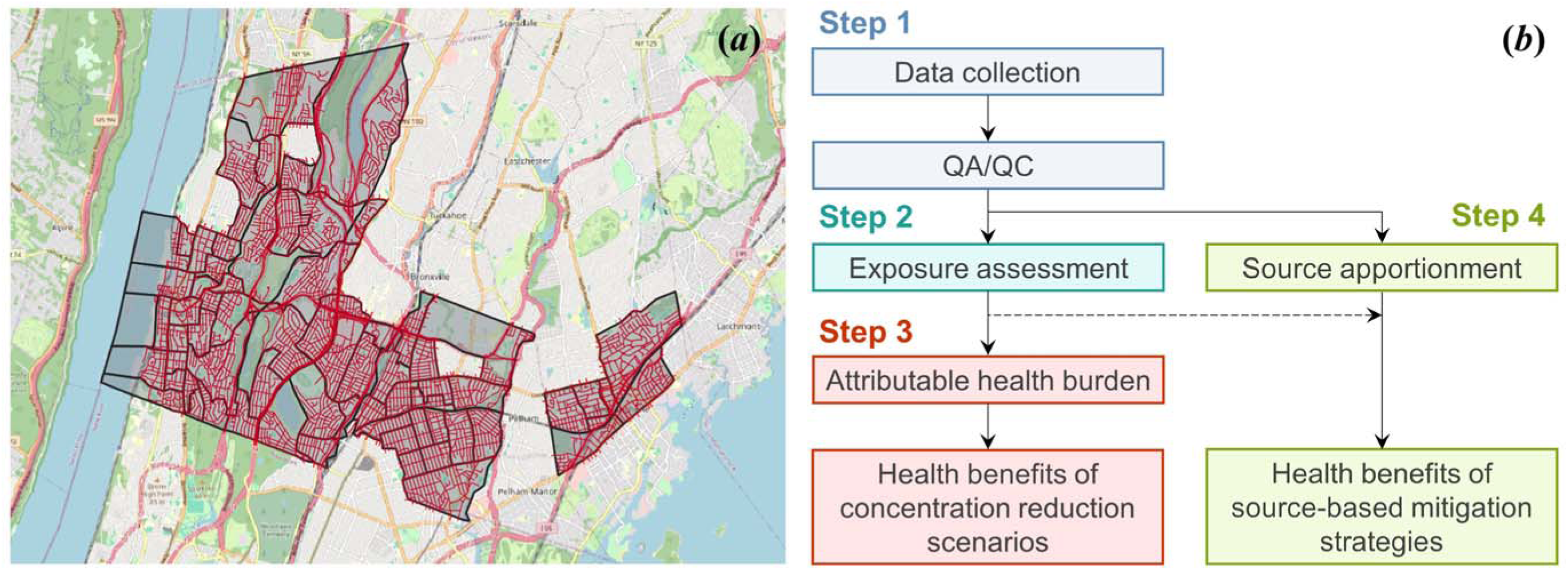
The one-year mobile monitoring campaign in Lower Westchester: (*a*) The study region (black polygons for census tracts and red lines for visited road segments); and (*b*) the integrated analytic framework of the mobile monitoring data.

### 2.1 Data collection

The New York State Department of Environmental Conservation (DEC) partnered with Aclima, Inc. to launch a one-year mobile monitoring campaign of multiple air pollutants in 10 disadvantaged communities (DACs) across New York state from September 2022 to August 2023. ^45^ The 10 DACs were identified by New York state’s Climate Justice Working Group (CJWG) based on a series of indicators on environmental burdens and climate change risk, as well as population characteristics and health vulnerabilities. This study develops a methodological framework using Lower Westchester – the southern portion of Westchester County, NY – as an example. Lower Westchester covers the communities of Yonkers, Mount Vernon, and New Rochelle (**Figure 1**; detailed spatial information in **Figure S1**), and is located at the interface of the New York City metropolitan area and suburban New York State.

In the mobile monitoring campaign, nine air pollutants, including fine particulate matter (PM_2.5_), black carbon (BC), ozone, nitrogen dioxide (NO_2_), nitric oxide (NO), carbon dioxide (CO_2_), carbon monoxide (CO), methane (CH_4_), and ethane (C_2_H_6_), were continuously measured at a 1-second resolution across at least 75% of the publicly accessible road segments. The campaign collected measurements along road segments while in motion between September 2022 and August 2023 across all four seasons and hours of day. A series of quality assurance and quality control (QA/QC) procedures were implemented, including routine sensor checks and sensor calibrations. Detailed information about this mobile monitoring campaign, instruments, and QA/QC procedures can be found in previous published papers and reports. ^45–47^

### 2.2 Exposure assessment

We estimated census tract-level annual average air pollution exposures based on the 1-second point-level measurements from the mobile monitoring campaign. Both the spatial and temporal aggregation approaches were carefully considered in this study. From the temporal perspective, we first examined the distribution of visits across months, days of week, and hours of day, and observed slightly higher sampling frequency in summer, fall, and daytime hours. Accordingly, measurements were categorized into four seasons, including spring (March – May), summer (June – August), fall (September – November), and winter (December – February). Days of week were categorized into weekdays and weekends. Based on diurnal patterns, weekday measurements were categorized into rush hours (6-9 and 4-7 pm), non-rush hours (10 am – 3 pm), and evening hours (0-5 am and 8-11 pm), whereas weekend measurements were categorized into daytime hours (6 am – 7 pm) and evening hours (0-5 am and 8-11 pm). This resulted in a total of 20 temporal strata. Each stratum was assigned a temporal weight based on its duration and used for temporally weighted averaging later. Details about the temporal balance checking and temporal weights for these 20 strata are available in the **Supporting Information (SI) 1 Section S1**.

From the spatial perspective, we selected the census block group level as the smallest spatial unit for data aggregation for several reasons. The block groups in our study area are very small (land area: median [Q1-Q3] = 0.16 [0.11-0.24] km^2^), allowing us to limit within-block-group spatial heterogeneity. In addition, all block groups were sampled frequently during the one-year mobile monitoring (152 [127-193] visits), with coverage spanning all four seasons and nearly all 20 temporal strata, supporting robust estimation of annual averages. To reduce undue influence of extreme observations, we calculated the median concentration for each visit within each block group with winsorization, i.e., visit-level medians above the block-group-specific 95th percentile or below the 5th percentile were truncated to these respective thresholds. We then computed a temporally weighted annual average based on the temporal weights in **Table S1**. Finally, we estimated the tract-level annual average exposures based on population-weighted block group estimates from American Community Survey (ACS) 5-year average data in 2023. In addition, we further compared our tract-level exposure estimates with two additional approaches: (1) generalized additive model (GAM) results previously provided by the original campaign (Aclima Inc). ^45^ and (2) using 100-meter road segments as the smallest spatial unit for data aggregation.

### 2.3 Health risk assessment

#### 2.3.1 Attributable health burden

In this study, PM_2.5_ and NO_2_ were selected for long-term health risk assessment due to the strength of their epidemiological evidence. ^48^ Ozone was excluded because many exposure-response relationships are based on the daily maximum 8-hour average (MDA8), which is difficult to derive from temporally sparse mobile monitoring data.

Based on the United States Environmental Protection Agency (U.S. EPA)’s co-benefits risk assessment (COBRA) tool, four health outcomes were selected for PM_2.5_, including all-cause mortality, stroke incidence, asthma incidence, and lung cancer incidence. ^49–53^ Three health outcomes were taken into consideration for NO_2_, including all-cause mortality, lung cancer incidence, and asthma incidence, mostly based on large-scale cohort studies in North America. ^5, 54, 55^ Detailed exposure-response relationships are listed in **Table S2**.

Using exposure estimates in Section 2.2 and exposure-response functions mentioned above, we evaluated the long-term health risks attributable to PM_2.5_ and NO_2_. The population attributable fraction (PAF) of PM_2.5_ or NO_2_ was calculated as below. ^5^

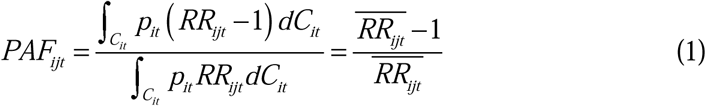

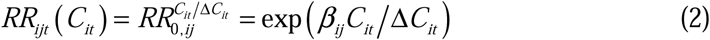

where *PAF_ijt_* is PAF of pollutant *i* and outcome *j* at tract *t*; *C_it_* is the concentration of pollutant *i* at tract *t*; *p_it_* is the population fraction under *C_it_* exposure; *RR_ijt_* is the total relative risk of pollutant *i* for outcome *j* at tract *t*; and *RR*_0,*ij*_ and β*_ij_* are the relative risk and coefficient of pollutant *i* for outcome *j* per a Δ*C_it_* increase in pollutant concentration, i.e., exposure-response relationship, obtained from previous epidemiological studies. The theoretical minimum risk exposure level (TMREL) of both pollutants was assumed as zero. Finally, the attributable rate per 100,000 of pollutant *i* for outcome *j* at tract *t* (denoted as *y_ijt_*) can be estimated by

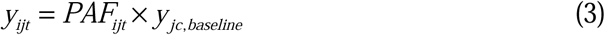

where *y_jc,baseline_* is the county-level baseline mortality and incidence rate per 100,000 in the corresponding age group (average of 2022 and 2023), which was obtained from the CDC WONDER and GBD 2023 database. ^5, 56^ Detailed baseline health data are available in **Table S3**.

A two-dimensional Monte Carlo simulation approach was used to estimate the uncertainty in attributable health burden. ^57–59^ The first dimension considered the spatial variability in air pollution exposure within each tract (using block group averages), and the second dimension accounted for the uncertainties in exposure-response functions as well as uncertainties due to limited temporal sampling within each block group. Details about uncertainty analysis can be found in **SI1 Section S2.2**.

#### 2.3.2 Exposure reduction scenarios

We quantified the health benefits of reducing PM_2.5_ and NO_2_ concentrations by different percentages (e.g., 5%, 10%, 15%, etc.) across all census tracts in our study area using the potential impact fraction (PIF):

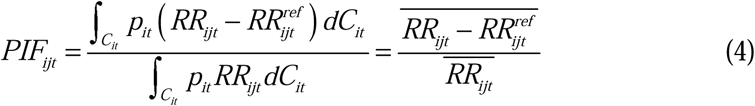

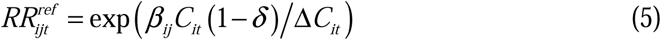

where *RR_ijt_^ref^* is the total relative risk of pollutant *i* after control for outcome *j* at tract *t*; δ is the exposure reduction percentage (e.g., 5%). The health benefit rate per 100,000 can be then estimated by

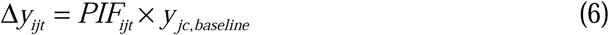

With tract-level population data from ACS, ^60^ we estimated the total health benefits in the whole study area. In addition, we ranked the 70 census tracts in our study region according to the health benefit number to identify areas that would benefit most from reducing PM_2.5_ or NO_2_ concentrations by different percentages.

### 2.4 Source-based mitigation

#### 2.4.1 Source apportionment

Source emission control is one of the most effective approaches for reducing the health risks attributable to air pollutants such as PM_2.5_ and NO_2_. We applied a weighted non-negative matrix factorization (NMF) for source apportionment of air pollution, which resolves the observed multipollutant data matrix (*X*) into one factor profile matrix (*F*) and one factor contribution matrix (*G*). It is closely related to positive matrix factorization (PMF) analysis used by U.S. EPA, ^61^ but is more easily implemented using open-source packages in R and Python. The model is

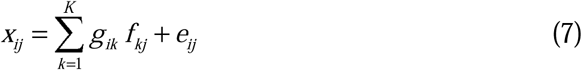

where *x_ij_* is the concentration of species *j* in sample *i*; *f_kj_* is the concentration of species *j* in factor *k*; *g_ik_* is the contribution of factor *k* in sample *i*; *e_ij_* is the residual; and *K* is the number of factors. The factor contribution and profile matrices are then obtained by minimizing the uncertainty-weighted sum of squares of the residuals when *F* and *G* matrices are constrained as non-negative matrices (details in **SI1 Section S3.1**). ^61^

We used 100-m road-segment data for NMF to preserve fine-scale variation in pollutant mixtures and facilitate the identification of source-related patterns that might be obscured by aggregation to census tracts. To prepare the input, we calculated the median concentration of each visit to each 100-m road segment, and used these values as inputs into one pooled NMF model. All nine pollutants were input into the NMF model, including PM_2.5_, BC, ozone, NO_2_, NO, CO, as well as background-subtracted CO_2_, CH_4_, and C_2_H_6_, where the daily minimum concentration of these three pollutants in the study area was defined as the background level, similar to a previous study in the greater Seattle area. ^62^

We tested NMF models with 2-6 factors and selected the optimal solution based on the maximum individual column mean (IM) and standard deviation (IS) of the scaled residuals, ^63, 64^ as well as the interpretability of the derived factors. Finally, we selected three factors, and derived the factor profiles (*f_kj_*) and factor contributions (*g_ik_*). The concentration of pollutant *j* from source *k* in sample *i* was calculated as *x_ij,k_*= *g_ik_f_kj_*. We conducted the spatial and temporal aggregation (described in Section 2.2) to obtain tract-level annual average source-specific pollutant exposure (*x_jk_*_,*t*_ for tract *t*), which can be further divided by the tract-level annual average total pollutant exposure (*x_j,t_*) to obtain the percentage of source contributions (*f_jk,t_* = *x_jk_*_,*t*_ / *x_j,t_*). Detailed information about source apportionment methodology can be found in **SI1 Section S3.1**.

#### 2.4.2 Health benefits of source mitigation

To support the DEC campaign’s aim of informing targeted mitigation within DACs, we evaluated source-specific interventions with direct policy relevance. These complement the scenarios in Section 2.3.2, which assume uniform percentage reductions in pollutant concentrations across census tracts without specifying mitigation strategies.

We proposed a hybrid approach to quantify the exposure reduction from source-based mitigation strategies, combining top-down source apportionment results and bottom-up emission reduction proportions, as shown in Equation (8). This approach assumes that the proportional reduction in source-related exposure equals the proportional reduction in source-specific emissions.

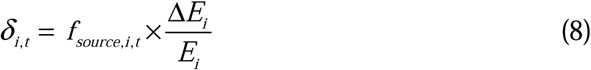

where δ*_i,t_* is the exposure reduction percentage of pollutant *i* at tract *t* used in the PIF formula (Equation (5)); *f_source,i,t_* is the proportion of source contribution in total PM_2.5_ or NO_2_ exposure at tract *t*, derived from the NMF model in Section 2.4.1; *E_i_* is the total emissions of pollutant *i* in Westchester County; and Δ *E_i_* is emission reduction through specific mitigation strategies. In this study, traffic emissions were identified as the dominant air pollution source, so *f_source,i,t_* is the proportion of traffic-related source contribution, and *E_i_* is the total vehicle emissions of pollutant *i* provided by U.S. EPA’s Motor Vehicle Emission Simulator (MOVES) (**Table S4**). We focused on two traffic-related mitigation strategies, including electric vehicle (EV) replacement and low emission zones (LEZs).

The EV replacement scenario considered replacing a specified fraction of gasoline- or diesel-vehicle travel with equivalent travel by EVs, evaluated separately for each fuel category. Replacement was applied across all vehicle classes within each fuel category, while total vehicle miles traveled remained unchanged. The EV replacement was assumed to eliminate all tailpipe emissions of PM_2.5_ and NO_2_, but retained brake- and tire-wear PM_2.5_ emissions from EVs. The corresponding emission reduction can be calculated as

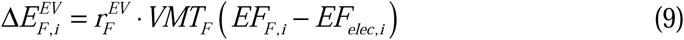

where *F* is the fuel type, i.e., gasoline or diesel; *r_F_^EV^* is the fraction of vehicle miles using fuel type *F* replaced by EVs (dimensionless); *VMT_F_* is the vehicle miles travelled by fuel type *F* (mile); and *EF_F,i_* and *EF_elec,i_* are the distance-based emission factors of pollutant *i* for fuel type *F* and EVs (g/mile), respectively.

The LEZ scenario assumed a specified reduction in gasoline- or diesel-vehicle miles within Westchester County, without replacement travel within that area. The resulting emission reduction includes decreases in not only tailpipe exhaust, but also brake- and tire-wear emissions:

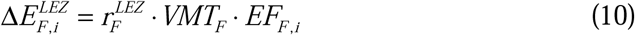

where *r_F_^LEZ^* is the fraction of vehicle miles eliminated. This scenario estimates the benefits of assumed vehicle travel reductions rather than predicting the effect of implementing a specific LEZ policy. Emission reductions calculated using Equation (9) or (10) were converted to tract-level exposure reductions using Equation (8), which were then used in Equations (4)-(6) to estimate the corresponding health benefits. All statistical analyses described in the Methods section were performed with R V4.5.2.

## 3 Results and discussion

### 3.1 Annual average exposure levels

The median (2.5th-97.5th percentiles) of tract-level annual average concentrations of PM_2.5_ and NO_2_ across the 70 census tracts were 6.8 (5.9-8.1) μg/m^3^ and 9.6 (6.0-12.9) ppb, respectively. The coefficient of variation (CV) for PM_2.5_ was 0.09, which was lower than 0.18 for NO_2_. This is probably because NO_2_ is more influenced by local emissions such as road traffic, whereas PM_2.5_ is often more attributed to the regional background. **Figure 2** (*a*) and (*b*) show the spatial distribution of the tract-level annual average concentrations (detailed results in **Table S8**). Substantially higher NO_2_ concentrations were observed in New Rochelle (southeastern part of the study region), which was adjacent to Interstate 95 (I-95) and U.S. Route 1 (US-1) highways. In contrast, higher PM_2.5_ concentrations were found in the central and southern parts of Yonkers, where many highways intersect and population density is high.

**Figure 2.**
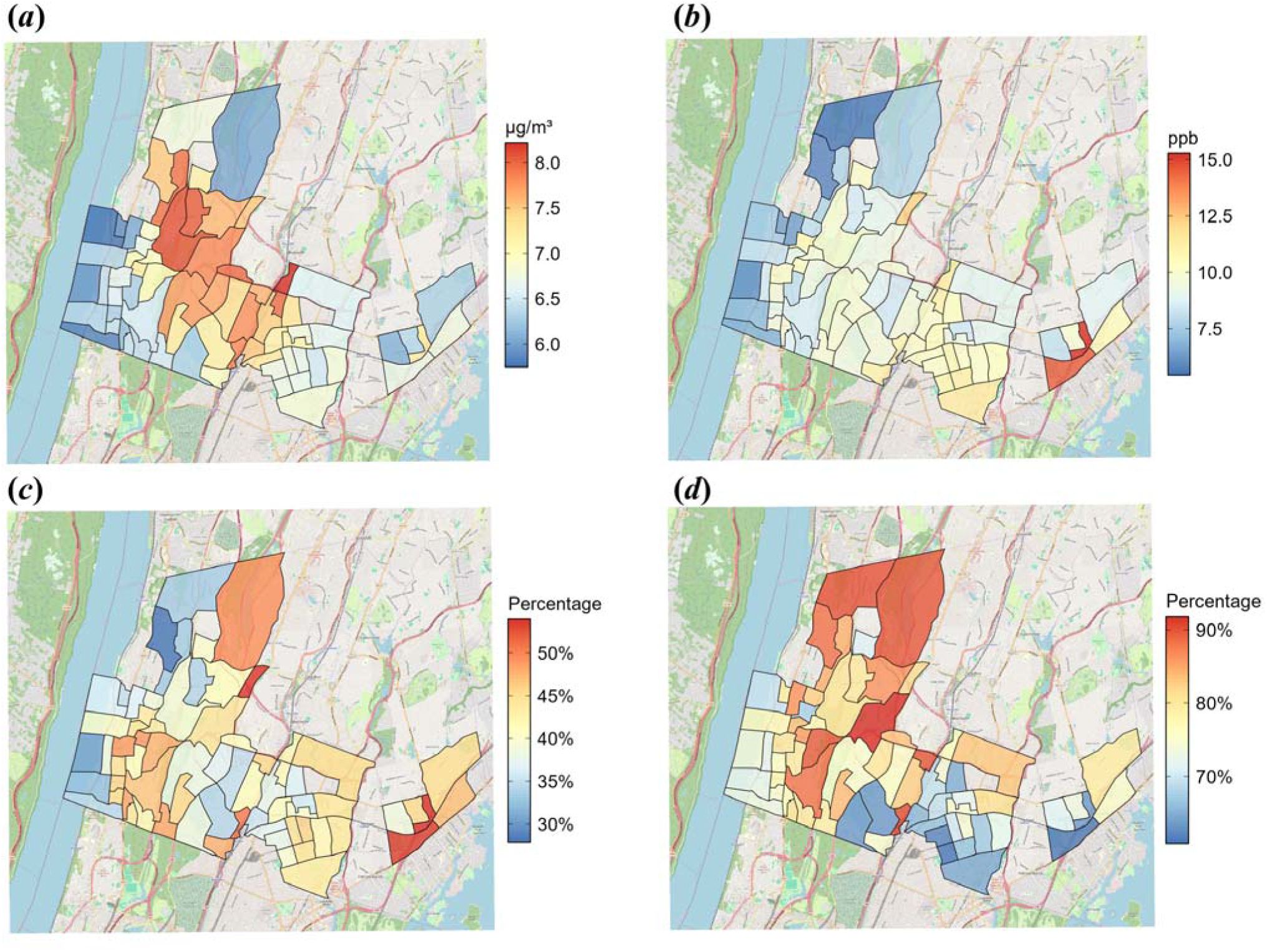
Exposure assessment results: Tract-level annual average concentrations of (*a*) PM_2.5_ (μg/m^3^) and (*b*) NO_2_ (ppb), and traffic-related source contributions to (*c*) PM_2.5_ and (*d*) NO_2_ in 70 census tracts in Lower Westchester.

We further compared the results of our block-group-based aggregation approach with those derived from Aclima’s GAM predictions and road-segment-based aggregation approach (**Figure S4** and **Table S9**). The GAM approach produced significantly higher annual PM_2.5_ estimates than our block-group-based aggregation approach (*p* < 0.001 from a paired Wilcoxon test; median difference = 0.79 μg/m^3^). The mobile monitoring campaign included more observations during summer, when PM_2.5_ concentrations were generally higher in the study region. This uneven seasonal distribution of the training data may have influenced the GAM fitting and contributed to the overestimation. In contrast, the GAM approach provided significantly lower annual NO_2_ estimates (*p* < 0.001; median difference = -0.98 ppb). Mobile monitoring can capture short-term, localized NO_2_ peaks during rush hours and near major roadways, whereas GAMs estimate smooth spatial and temporal concentration surfaces that may attenuate these localized peaks by shrinking extreme observations toward surrounding average levels. This smoothing effect may have contributed to the lower NO_2_ estimates.

Exposure estimates from Aclima’s road-segment-based aggregation approach were more similar to those from our primary, block-group-based approach. The slight differences may be attributable to the exclusion of approximately 19% of road segments that did not meet the minimum requirement for the number of visits (< 20), seasons (< 3), or temporal strata (< 12). These excluded segments were predominantly short local neighborhood roads. Although the block-group-based approach introduces some spatial averaging relative to the road-segment-based approach, the median block-group area was only 0.16 km^2^, indicating that aggregation was performed at a relatively fine spatial scale. Therefore, the resulting spatial smoothing is likely minimal and preferred in order to ensure the full monitoring data collected for the study area can be included into the exposure assessment.

### 3.2 Attributable health burden and disparities (530 words)

The attributable health burden of PM_2.5_ and NO_2_ for four health outcomes across our study region during 2022-2023 are summarized in **Table S7**. On one hand, PM_2.5_ exposure led to an attributable all-cause mortality rate of 71.0 (95% uncertainty interval (UI): 51.4 – 90.4) per 100,000 aged over 18, accounting for 7.6% (5.5% – 9.6%) of baseline mortality. On the other hand, NO_2_ exposure contributed to 46.9 (39.0 – 54.4) all-cause deaths per 100,000 aged over 18, or 5.0% (4.1% – 5.8%) of baseline mortality. The PM_2.5_-attributable health burden for all-cause mortality, lung cancer incidence, and asthma incidence were all higher than the NO_2_-attributable health burden, and PM_2.5_ has been additionally associated with stroke incidence.

In addition, **Figure 3** (*a*) and (*b*) illustrate the spatial distribution of all-cause mortality burden attributable to PM_2.5_ and NO_2_ in the 70 census tracts, respectively (details in **Table S10**). As the county-level baseline mortality rate was fixed across different census tracts, the spatial pattern of the estimated disparities in attributable mortality burden resulted from air pollution exposure disparities. The same patterns can be found for other health outcomes, including stroke incidence (**Figure S5**), lung cancer incidence (**Figure S6**), and asthma incidence (**Figure S7**). At the census tract with highest attributable burden, PM_2.5_ accounted for 8.9% of all-cause mortality, 2.8% of stroke incidence, 26.6% of lung cancer incidence, and 30.1% of asthma incidence, while NO_2_ accounted for 8.0% of all-cause mortality, 2.9% of lung cancer incidence, and 21.4% of asthma incidence.

**Figure 3.**
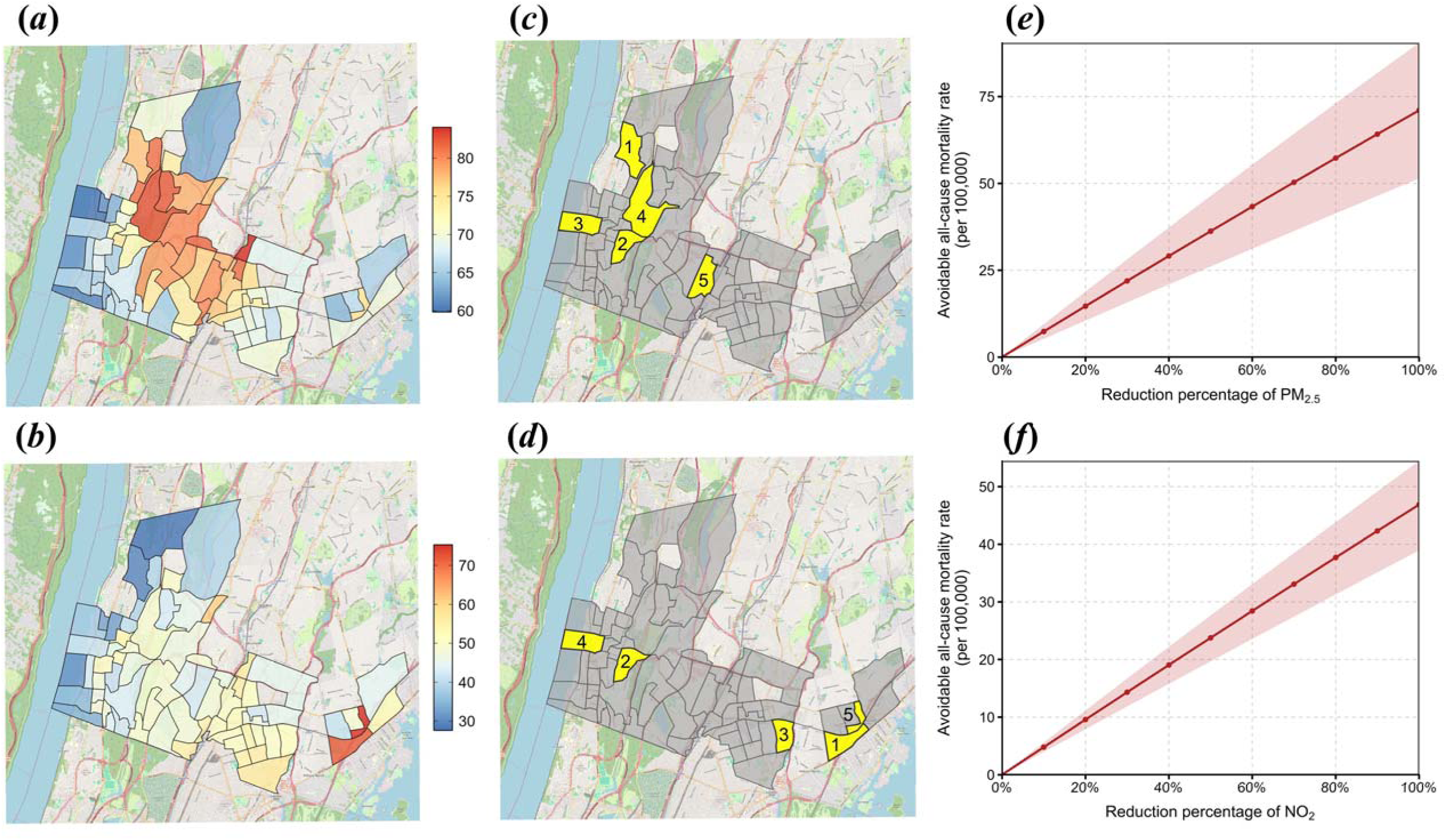
All-cause mortality burden: All-cause mortality rate per 100,000 aged over 18 attributable to (*a*) PM_2.5_ and (*b*) NO_2_; Top 5 census tracts with the highest avoidable all-cause mortality number by reducing (*c*) PM_2.5_ and (*d*) NO_2_ by 20%; and avoidable all-cause mortality rate per 100,000 across the whole study region due to different reduction percentages of (*e*) PM_2.5_ and (*f*) NO_2_.

Based on the estimated attributable health burden of the air pollution exposure during 2022-2023, health benefits were further quantified when PM_2.5_ and NO_2_ were reduced by different percentages in all census tracts. **Figure 3** (*e*) and (*f*) illustrate the relationship between avoidable all-cause mortality rate per 100,000 and the reduction percentage of PM_2.5_ and NO_2_, respectively, both of which exhibited approximately linear trends (detailed results in **Tables S11-S12**). Specifically, a 20% reduction in PM_2.5_ and NO_2_ concentrations across all census tracts would avoid 14.7 (10.5 – 18.8) and 9.6 (7.9 – 11.2) all-cause deaths per 100,000, respectively. Increasing the reduction to 50% would further increase the avoidable all-cause deaths per 100,000 to 36.2 (26.1 – 46.4) for PM_2.5_ and 23.8 (19.7 – 27.6) for NO_2_. However, air pollution exposure levels and the size of the exposed population varied considerably across census tracts, thus leading to substantial spatial differences in the estimated health benefits. Therefore, **Figure 3** (*c*) and (*d*) identify the top 5 census tracts with the largest numbers of avoidable all-cause deaths under a 20% reduction in PM_2.5_ and NO_2_. These tracts achieved the greatest health benefits because of either higher pollutant concentrations or a larger exposed population. For instance, in **Figure 3** (*c*), the higher benefits in tracts 1-3 were primarily driven by their larger populations aged over 18 years old (**Figure S8**), whereas the higher benefits in tracts 4-5 were mainly attributable to their elevated PM_2.5_ concentrations.

### 3.3 Health benefits of mitigation strategies

A total of three different sources were identified by the NMF model, including traffic emissions, photochemical regional background, and fossil fuel system emissions (**Section S3.1**). The factor profiles are provided in **Figure S10**. Detailed factor interpretation is provided in **Section S3.2**, which combined the evidence of tracers in factor profiles as well as spatial, seasonal and diurnal variation in factor contributions. **Figure 2** (*c*) and (*d*) and **Table S8** suggest that traffic emissions accounted for 25%-55% of PM_2.5_ exposure and 60%-90% of NO_2_ exposure in Lower Westchester. Therefore, our mitigation strategies were targeted at reducing traffic-related emissions, including EV replacement and LEZ.

**Figure 4** (*a*) and (*b*) provide the quantitative relationship between avoidable all-cause mortality rate and fraction of gasoline/diesel vehicles replaced by electric ones for PM_2.5_ and NO_2_, respectively (details in **Tables S13-S14**). A 20% EV replacement of gasoline vehicles can reduce PM_2.5_-related and NO_2_-related all-cause mortality rate by 2.1 (1.5-2.7) and 2.3 (1.9-2.7) per 100,000, respectively. In contrast, replacing 20% of diesel vehicles by EVs can decrease PM_2.5_-related and NO_2_-related all-cause mortality rate by 3.4 (2.4-4.3) and 5.0 (4.1-5.8) per 100,000, yielding 4.8% and 10.7% reduction in the attributable mortality burden, respectively. Although gasoline vehicles accounted for approximately 90% of the total miles travelled in Westchester County, diesel vehicles contributed the largest portion of emissions, i.e., 68% of NO_2_ emissions and 55% of total PM_2.5_ emissions (**Table S4**). Among all diesel vehicles, combination long-haul trucks contributed the largest proportion of emissions, accounting for 42% and 45% of PM_2.5_ and NO_2_ emissions from all diesel vehicles, respectively (**Table S19**). Therefore, replacing diesel vehicles could bring larger health benefits to Lower Westchester. In addition, the health benefits of EV replacement for NO_2_ outweighed those for PM_2.5_, likely because NO_2_ concentrations are more contributed by traffic emissions than PM_2.5_ from the source apportionment analysis.

**Figure 4.**
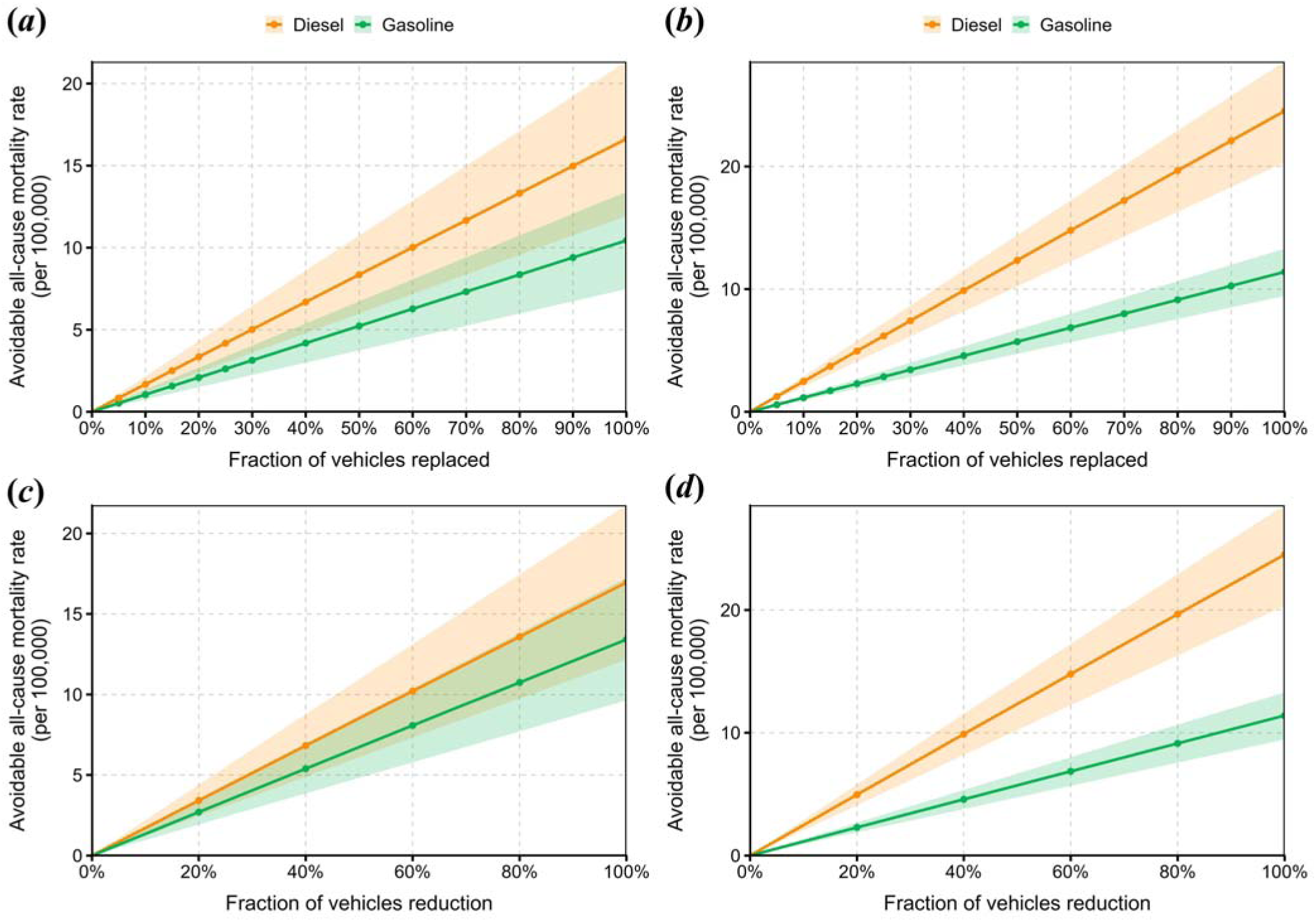
Avoidable all-cause mortality rate per 100,000 aged over 18 due to EV replacement for (*a*) PM_2.5_ and (*b*) NO_2_ and low emission zone for (*c*) PM_2.5_ and (*d*) NO_2_.

The second mitigation strategy was LEZ, which restricted gasoline and diesel vehicles from entering the study region. **Figure 4** (*c*) and (*d*) illustrate the relationship between avoidable all-cause mortality rate and fraction of reduced gasoline- or diesel-vehicle miles for PM_2.5_ and NO_2_, respectively (details in **Tables S15-S16**). A 20% reduction in gasoline and diesel vehicles can reduce 2.7 (1.9-3.5) and 3.4 (2.4-4.4) PM_2.5_-attributable all-cause deaths per 100,000, respectively. Compared with EV replacement, restricting vehicle travels would also reduce non-exhaust emissions from brake and tire wear, resulting in slightly greater PM_2.5_-related health benefits. This additional benefit was more pronounced for gasoline vehicles because tire and brake wear constituted a larger proportion of total PM_2.5_ emissions from gasoline vehicles than from diesel vehicles. In contrast, for NO_2_, the estimated health benefits of vehicle restriction were identical to those of the EV replacement, as electric vehicles produce no NO_2_ emissions. It should be noted that this analysis quantified the benefits associated with reductions in vehicle miles rather than the overall impact of implementing a LEZ policy. Estimating the causal relationship between LEZ implementation and changes in vehicle activity would require local observational evidence, which is currently unavailable in our study region. Nevertheless, the estimated benefits of vehicle reduction are also relevant to other transportation demand management strategies that reduce vehicle travel, including improvements in public transit, walking and cycling infrastructure, congestion pricing, and teleworking. Among these strategies, congestion pricing has recently been evaluated in a quasi-experimental study following its implementation in New York City in 2025, which reported a 22% reduction in ambient PM_2.5_ concentration ^65^. Assuming a similar reduction for NO_2_, we estimated that congestion pricing could prevent approximately 16.1 (11.6-20.7) and 10.5 (8.7-12.3) all-cause deaths per 100,000 population attributable to PM_2.5_ and NO_2_ in Lower Westchester, respectively (**Table S17**).

### 3.4 Comparison with previous studies on traffic-related mitigation strategies

Large-scale vehicle electrification has primarily been assessed through scenario modeling or observational data analysis rather than quasi-experimental design, ^66–70^ because few cities or regions have achieved sufficient EV penetration to enable robust causal evaluation. Consequently, we compared our results with currently available modeling or observational evidence in the United States. Since different studies may use quite different exposure-response functions to estimate health impacts, it is challenging to directly compare the attributable health burden across studies. Therefore, we devoted more attention to the effect of traffic-related mitigation on air pollutant concentrations. For instance, Camilleri et al. applied the two-way coupled Community Multi-scale Air Quality (CMAQ) and Weather Research and Forecasting (WRF) modelling system to simulate the effect of 30% diesel heavy-duty vehicle (HDV) electrification near Chicago, IL. ^66^ They found that 30% EV replacement of HDVs could reduce PM_2.5_ and NO_2_ concentrations by 2.2% and 7.9%, respectively. ^66^ Under 30% EV replacement of diesel vehicles, our study found that PM_2.5_ and NO_2_ concentrations can be reduced by 6.8% and 15.6%, respectively. The higher proportions were observed in this study probably because our study area was small within populated urban areas (52.3 km^2^) whereas the study of Camilleri et al. covered large urban and rural areas across multiple counties near Chicago (>90,000 km^2^). Traffic emissions usually have a substantially greater contribution to air pollution in urban areas. Besides, Camilleri et al. applied a chemical transport model with a coarser resolution (1.3 km), which may spatially smooth out the influence of localized traffic emissions and lead to potential underestimation. This, in turn, reinforced the fine-resolution strength of our mobile monitoring approach. Eckel et al. adopted a longitudinal observational design to examine the associations between the number of annual light-duty zero-emission vehicle (ZEV) registration and NO_2_ reduction in California from 2019 to 2023. ^67^ They revealed that NO_2_ concentration decreases by 1.1% per within-ZCTA increase of 200 ZEVs (approximately 1.5% of total registered vehicles). ^67^ The median within-ZCTA increase of ZEVs was 272 from 2019 to 2023, which corresponds to about 2% of all vehicles and 1.5% reduction in NO_2_. In this study, replacing 2% of gasoline and diesel vehicle miles travelled with EV travel was estimated to reduce NO_2_ concentrations by 1.5% (i.e., 0.5% and 1.0% from replacing gasoline and diesel vehicles, respectively; see **Table S18**). The similar magnitude of NO_2_ reductions provides contextual support for the plausibility of our estimates, although differences in fleet scope (light-duty vehicles versus gasoline and diesel vehicles across duty classes), electrification metrics (registration counts versus vehicle miles traveled), and NO_2_ measurements limit direct quantitative comparison.

European countries have led the implementation of LEZ and ultra low emission zone (ULEZ) policies to mitigate traffic-related air pollution in the past two decades. London introduced a London-wide LEZ in 2008 primarily targeting high-emitting diesel vehicles, followed by the launch of the ULEZ in Central London in 2019, which applied emission-based charges to non-compliant light-duty vehicles, including older gasoline and diesel vehicles. ^71^ The ULEZ was subsequently expanded to Inner London in 2021 and to all Greater London in 2023. Tong et al. adopted a quasi-experimental design to investigate the causal effect of the ULEZ policy for Central London in 2019. ^71^ They found that, after three months of the ULEZ policy, the number of non-compliant vehicles was reduced by 31.0%, causally resulting in 19.6% and 8.2% of NO_2_ reduction and 12.7% and 0.4% of PM_2.5_ reduction in urban traffic and background sites in Central London, respectively. ^71^ In this study, a 30% reduction in gasoline and diesel vehicle miles travelled can lead to a decline of NO_2_ by 22.8% and PM_2.5_ by 12.5% (**Table S18**), which are of a similar magnitude to the results at urban traffic sites from Tong et al. Another systematic review on longitudinal studies with data before and after LEZ implementation consistently shows that LEZ can significantly reduce the risk of cardiovascular diseases by 2.1%-13.0% across evidence from Germany, UK, and Japan, where PM_2.5_ is often considered as an important contributor to cardiovascular diseases. ^72^ This further validates the effectiveness of LEZ intervention.

In addition, several review papers have summarized global observational and quasi-experimental studies evaluating a wide range of traffic-related interventions and their impacts on air pollution and health outcomes, including speed limit reduction, even-odd license plate restriction, vehicle retrofitting, and other traffic management interventions. ^72–75^ Although scenario-based modeling of these interventions was beyond the scope of the present study because of limited data availability, the evidence from these real-world evaluations provides valuable insights into the effectiveness of traffic-related mitigation strategies and may help inform future policy development.

### 3.5 Strengths, limitations, and implications

To our knowledge, this is among the first studies to develop an integrated source-to-health decision-support framework for long-term mobile monitoring of air pollution, linking high-resolution exposure assessment, health burden estimation, source apportionment, and quantitative evaluation of mitigation strategies within DACs. Previous mobile monitoring studies have primarily focused on producing high-resolution air pollution exposure maps or identifying local pollution sources. In contrast, this proposed framework extends these applications by systematically translating mobile monitoring observations into population health impacts and quantitative prioritization of mitigation strategies. This workflow provides a practical tool for environmental agencies to identify where health risks are greatest, which emission sources contribute most to those risks, and which mitigation strategies may yield the largest health benefits under limited resources. Although conventional CTMs can more comprehensively represent the relationships among emissions, atmospheric processes, and pollutant concentrations when evaluating the mitigation strategies, the proposed mobile-monitoring-based framework provides real-world field measurements with substantially finer spatial resolution, enabling the characterization of high-resolution pollution patterns and health disparities across census tracts. In addition, to demonstrate the novel framework, we used a long-term mobile monitoring campaign in Lower Westchester, which had higher spatial coverage (i.e., over 75% of roads in the study region), higher temporal resolutions (i.e., second-level), and longer temporal durations (i.e., one year) than many previous short-term campaigns. Although demonstrated only in Lower Westchester, this framework is generalizable to other cities and regions where repeated mobile monitoring measurements, health data, and emission inventories are available.

This study also has several limitations. First, the health benefits of mitigation strategies were estimated using a hybrid approach that combined source apportionment results with emission reductions from the MOVES model. This approach assumes an approximately proportional relationship between reductions in traffic emissions and traffic-related pollutant concentrations, without explicitly simulating atmospheric transport and chemical processes. The county-level MOVES outputs also did not consider the variations of fleet across different roads and may not fully capture real-world vehicle emissions. ^76^ Future studies could integrate this framework with CTMs to combine the physical realism of CTMs with the high spatial resolution of mobile monitoring. Second, the mobile monitoring campaign measured the on-road and roadside pollutant concentrations. Although temporal weighting and spatial aggregation to block groups and census tracts were applied, the estimated annual average concentrations may still overestimate long-term population exposure.^77, 78^ Third, the evaluation of mitigation strategies did not consider the combined effects of real-world traffic-related policies. For example, EV replacement may increase electricity demand and associated upstream emissions from power plants. LEZs may alter traffic speed, fleet composition, and travel behavior, thus simultaneously influencing ambient pollutant concentrations. Our scenarios assumed replacement and restriction of existing vehicles while holding the overall fleet size constant. We did not consider potential future growth in the vehicle fleet, which could offset some of the emission reductions and associated health benefits from electrification. These system-level responses were beyond the scope of this study but warrant consideration when evaluating long-term, large-scale policy impacts. Fourth, uncertainties can arise from health risk assessment and source apportionment. County- or state-level baseline health data and nationwide exposure-response functions were used because more localized data were unavailable, which may not fully represent local population susceptibility. Disadvantaged tracts probably have higher baseline rates, so the true disparity is probably larger than the estimate. Although NMF factors were carefully diagnosed and interpreted, some uncertainties remain in source attribution and may influence the estimated source-specific mitigation benefits. Despite these limitations, the proposed transferable framework bridges the gap between high-resolution monitoring and actionable mitigation prioritization, thereby supporting future environmental justice research and evidence-based air quality control actions.

## Associated content

Supporting information 1: Temporal balance checking (Section S1), health risk assessment (Section S2), and source apportionment (Section S3); Supporting information 2: Detailed results of exposure assessment, health risks, and health benefits of source mitigation.

## Data Availability

All data produced in the present work are contained in the manuscript.

https://wonder.cdc.gov

https://vizhub.healthdata.org/gbd-results

## Acknowledgment

This research was supported by the Energy Justice Law and Policy Center (EJLPC) and Windward Fund. We also acknowledge New York State Department of Environmental Conservation and Aclima for providing the mobile monitoring data, as well as the EJLPC advisory group.

## Notes

The authors declare no competing financial interests.

## Notes

### Competing Interest Statement

The authors have declared no competing interest.

### Author Declarations

The baseline mortality data are available in CDC WONDER database (https://wonder.cdc.gov). The baseline incidence data are available in GBD 2023 database (https://vizhub.healthdata.org/gbd-results).

