## Supplementary Material 1 for "From high-resolution air pollution to community health and mitigation prioritization: A source-to-health framework using mobile monitoring data"

* Corresponding author, E-mail: liunr24@uw.edu


**Note:** There are 3 sections, 15 figures, and 19 tables in the Supporting Information. Tables S8-S19 are available in the *Supporting Information* 2.

### Contents


**Section S1 Temporal balance checking** ... S4

**Section S2 Health risk assessment** ... S5

- **S2.1 Exposure-response functions and baseline data** ... S5
- **S2.2 Uncertainty analysis** ... S5

**Section S3 Source apportionment** ... S7

- **S3.1 Non-negative matrix factorization (NMF) analysis** ... S7
- **S3.2 Factor interpretation** ... S8

**Tables** ... S11

- **Table S1.** Temporal weights for 20 temporal strata across one year. ... S11
- **Table S2.** Exposure-response functions of $PM_{2.5}$ and $NO_2$ used in this study. ... S12
- **Table S3.** Baseline mortality and incidence data used in this study. ... S12
- **Table S4.** Total traffic-related emissions in Westchester County, NY in 2023 output from U.S. EPA MOVES. ... S13
- **Table S5.** Schematic for the two-dimensional Monte Carlo approach. ... S13
- **Table S6.** MDLs of nine air pollutants collected through the mobile monitoring campaign. ... S14
- **Table S7.** Mean and 95% UI of attributable health burden of $PM_{2.5}$ and $NO_2$ across our study region during 2022-2023. ... S14

**Figures** ... S15

- **Figure S1.** Map of study region, including Yonkers, Mount Vernon, and New Rochelle, as well as several major highways. ... S15
- **Figure S2.** Number of 100-m road segment visits in different (A) months, (B) days of week, and (C) hours of day across the study region during the one-year mobile monitoring campaign. ... S16
- **Figure S3.** Number of 100-m road segment visits in different seasons, days of week, and hours of day for each of 70 census tracts in our study region. ... S17
- **Figure S4.** Comparison of tract-level annual averages between block-group-based approach and (A, C) GAM predictions or (B, D) road-segment-level approach. (A) and (B) are for $PM_{2.5}$, while (C) and (D) for $NO_2$. ... S18
- **Figure S5. Stroke incidence burden:** (*a*) Stroke incidence rate per 100,000 attributable to $PM_{2.5}$; (*b*) Top 5 census tracts with the highest avoidable stroke incidence number by reducing $PM_{2.5}$ by 20%; and (*c*) avoidable stroke incidence rate per 100,000 across the whole study region due to different $PM_{2.5}$ reduction percentages. ... S19
- **Figure S6. Lung cancer incidence burden:** Baseline all-cause mortality rate per 100,000 attributable to (*a*) $PM_{2.5}$ and (*b*) $NO_2$; Top 5 census tracts with the highest avoidable all-cause mortality number by reducing (*c*) $PM_{2.5}$ and (*d*) $NO_2$ by 20%; and avoidable all-cause mortality rate per 100,000 across the whole study region due to different reduction percentages of (*e*) $PM_{2.5}$ and (*f*) $NO_2$. ... S20
- **Figure S7. Asthma incidence burden:** Baseline all-cause mortality rate per 100,000 attributable to (*a*) $PM_{2.5}$ and (*b*) $NO_2$; Top 5 census tracts with the highest avoidable all-cause mortality number by reducing (*c*) $PM_{2.5}$ and (*d*) $NO_2$ by 20%; and avoidable all-cause mortality

rate per 100,000 across the whole study region due to different reduction percentages of (*e*) $PM_{2.5}$ and (*f*) $NO_2$. ... S21

**Figure S8.** Spatial distribution of population count for (*a*) population aged over 18; (*b*) population over 50; (*c*) population over 65; and (*d*) population aged below 20. ... S22

**Figure S9.** Maximum individual column mean (IM) and standard deviation (IS) of the scaled residuals for different number of factors in the weighted NMF model. ... S23

**Figure S10.** Factor profiles derived from the weighted NMF model. ... S24

**Figure S11.** Temporally weighted average factor contribution of Factor 1 [traffic emissions] (*a*) at the annual scale, (*b*) in four different seasons, and (*c*) during different hours in a day. ... S25

**Figure S12.** Temporally weighted average factor contribution of Factor 2 [photochemical regional background] (*a*) at the annual scale, (*b*) in four different seasons, and (*c*) during different hours in a day. ... S26

**Figure S13.** Temporally weighted average factor contribution of Factor 3 [fossil fuel system emissions] (*a*) at the annual scale, (*b*) in four different seasons, and (*c*) during different hours in a day. ... S28

**Figure S14.** Health benefits of EV replacement for (*a*) $PM_{2.5}$ and stroke incidence, (*b*) $PM_{2.5}$ and lung cancer incidence, (*c*) $PM_{2.5}$ and asthma incidence, (*d*) $NO_2$ and lung cancer incidence, and (*e*) $NO_2$ and asthma incidence. ... S29

**Figure S15.** Health benefits of low emission zone for (*a*) $PM_{2.5}$ and stroke incidence, (*b*) $PM_{2.5}$ and lung cancer incidence, (*c*) $PM_{2.5}$ and asthma incidence, (*d*) $NO_2$ and lung cancer incidence, and (*e*) $NO_2$ and asthma incidence. ... S30

**References** ... **S31**

### Section S1 Temporal balance checking

The temporal balance checking is very important for accurate annual average exposure estimates based on mobile monitoring data. Specifically, this checking aims to examine the distribution of visits across months, days of week, and hours of day, and help determine if additional temporal weights need careful consideration.

We first checked the distribution of visits across our study region. It should be noted here that multiple measurements within the same hour in each 100-m road segment were considered as one visit. As shown in **Figure S2**, there were much more visits in August and September among all months, and less visits during evening hours and non-rush hours in the afternoon. The number of visits were evenly distributed among different days of week. Then, **Figure S3** further illustrates the distribution of visits across different time periods in 70 census tracts separately. Overall decent temporal balance was observed in most census tracts. However, in some census tracts, we found similar patterns as **Figure S2**, i.e., more visits in summer and on weekdays, and less visits during evening hours.

Therefore, we followed previous studies to assign temporal weights to different time periods. As mentioned in **Section 2.2** in the main text, we divided the year into four seasons, including spring (March – May), summer (June – August), fall (September – November), and winter (December – February). Days of week were categorized into weekdays and weekends. Based on diurnal patterns, we defined rush hours (6-9 and 4-7 pm), non-rush hours (10 am – 3 pm), and evening hours (0-5 am and 8-11 pm) for weekdays, and daytime hours (6 am – 7 pm) and evening hours (0-5 am and 8-11 pm) for weekends. A total of 20 temporal strata were finally obtained. Each stratum was assigned a temporal weight based on its duration and used for temporally weighted averaging later. The temporal weights can be found in **Table S1**, including seasonal weights and within-season weights. The seasonal weights should be multiplied with within-season weights to derive the combined weights. For example, for non-rush hours on weekdays in spring, the combined temporal weights should be 1/4 (spring) * 5/7 (weekday) * 6/24 (non-rush hours) = 5/112. If some spatial units have missing strata (e.g., only 19 strata with available measurements), all the combined temporal weights needed to be normalized to ensure that the sum of all weights equals one.

### Section S2 Health risk assessment

#### S2.1 Exposure-response functions and baseline data

Based on U.S. EPA’s COBRA tool and other large-scale cohort studies, four outcomes have been included for $PM_{2.5}$ (i.e., all-cause mortality, stroke incidence, lung cancer incidence, asthma incidence), and three outcomes for $NO_2$ (i.e., all-cause mortality, lung cancer incidence, asthma incidence). Detailed exposure-response relationships are available in **Table S2**. The theoretical minimum risk exposure level (TMREL) is zero. In addition, the baseline rates of these outcomes were collected from CDC WONDER and GBD 2023 database, which can be found in **Table S3**.

#### S2.2 Uncertainty analysis

This section provides more details for the two-dimensional Monte Carlo simulation used in the uncertainty analysis [1-3]. **Table S5** illustrates how two-dimensional Monte Carlo simulation works for one census tract. The basic principle of this approach is the law of large numbers, which approximates the integral part in the PAF formula (Equation (1)) as the expectation of simulated samples.

The first dimension considered the spatial variability in air pollution exposure within each tract. In this dimension, 1000 concentrations were randomly sampled from all block groups within each county weighted by block-group-level population, i.e., $C_1$, ……, $C_{1000}$. The subscripts represent different block groups.

The second dimension accounted for the uncertainties in exposure-response functions as well as uncertainties due to limited temporal sampling within each block group. For exposure-response functions, if relative risks per unit increase of exposure (i.e., $RR_0$) were provided, 1000 $RR_0$s were randomly sampled from the log-normal distribution of $RR_0$ (log $RR_0$ is approximately normally distributed when sample size is large), i.e., $RR_0^{(1)}$, ……, $RR_0^{(1000)}$. Then the exposure-response function becomes $\mathrm{RR}^{(\mathrm{b})}(\cdot)=[RR_0^{(\mathrm{b})}]^{C/\Delta C}$. If beta was provided by epidemiological studies, 1000 betas were randomly sampled from the normal distribution of beta, i.e., $\beta^{(1)}$, ……, $\beta^{(1000)}$. Then the exposure-response function becomes $\mathrm{RR}^{(\mathrm{b})}(\cdot)=\exp[\beta^{(\mathrm{b})}C/\Delta C]$. For the uncertainty from limited temporal sampling within each block group, we performed a bootstrap resampling within each of the 20 temporal strata (season + weekday/weekend + rush/non-rush/evening hours) for each block group. This stratified bootstrap aims to keep the temporal structure of data from each block group. Each bootstrap run generated all block-group-level annual exposure estimates within this census tract, composing the vector $\mathbf{C}^{(\mathrm{b})}=[\mathrm{C}_1^{(\mathrm{b})}, \mathrm{C}_2^{(\mathrm{b})}, ……]$. The superscripts represent different uncertainty runs.

Then, we averaged each row of $RR$s to obtain 1000 average relative risks, so as to average the variability and retain the uncertainty in the exposure-response relationships. Then the PAF can be estimated for each row, which gives a total of 1000 PAFs. Using these 1000 PAFs, the 1000 attributable health risks can be estimated, which formed the distribution of itself. Finally, the mean and $2.5^{th}$ to $97.5^{th}$ percentiles of the 1000 simulated attributable health risks are reported as the mean and 95% uncertainty interval (UI).

### Section S3 Source apportionment

#### S3.1 Non-negative matrix factorization (NMF) analysis

A weighted non-negative matrix factorization (NMF) was applied in this study for source apportionment of air pollution, which resolves the observed data matrix ($X$) into one factor profile matrix ($F$) and one factor contribution matrix ($G$). The model is

$$x_{ij} = \sum_{k=1}^{K} g_{ik} f_{kj} + e_{ij} \tag{S1}$$

where $x_{ij}$ is the concentration of species $j$ in sample $i$; $f_{kj}$ is the concentration of species $j$ in factor $k$; $g_{ik}$ is the contribution of factor $k$ in sample $i$; $e_{ij}$ is the residual; and $K$ is the number of factors. The factor contribution and profile matrices are then obtained by solving the following constrained optimization problem:

$$\begin{aligned} &\{G, F\} = \underset{G,F}{\arg\min}\, Q = \underset{G,F}{\arg\min} \sum_{i=1}^{I} \sum_{j=1}^{J} w_{ij} \left( x_{ij} - \sum_{k=1}^{K} g_{ik} f_{kj} \right)^2 \\ &s.t. \quad g_{ik} \geq 0, f_{kj} \geq 0 \end{aligned} \tag{S2}$$

where $w_{ij}$ is the weight for sample $i$ and species $j$. If the weight equals the inverse of squared uncertainties, the optimization problem is the same as positive matrix factorization (PMF) analysis used by U.S. EPA [4].

In this study, the concentration $x_{ij}$ and the weight $w_{ij}$, which were input into the PMF model, was estimated by Equations (S3) and (S4) below [4].

$$x_{ij} = \begin{cases} \dfrac{1}{2} MDL_j, x_{ij} < MDL_j \\ x_{ij}, x_{ij} \geq MDL_j \\ 0, \text{if } x_{ij} \text{ is missing} \end{cases} \tag{S3}$$

$$w_{ij} = \begin{cases} \dfrac{1}{\sigma_{ij}^2}, \text{if } x_{ij} \text{ is available} \\ 0, \text{if } x_{ij} \text{ is missing} \end{cases} \tag{S4}$$

where $MDL_j$ is the method detection limit for species $j$; and the uncertainty $\sigma_{ij}$ can be calculated according to EPA PMF guideline as [4]

$$\sigma_{ij} = \begin{cases} \dfrac{5}{6} MDL_j, x_{ij} < MDL_j \\ \sqrt{\left(ErrF_j \times x_{ij}\right)^2 + \left(0.5MDL_j\right)^2}, x_{ij} \geq MDL_j \end{cases} \tag{S5}$$

where $ErrF_j$ is the error fraction of concentrations of species $j$, which was assumed as 10% due to lack of collocation data. Since each visit to a 100-m road segment took a very short time (around 10 seconds), we took the Aclima’s sensor precision data under 8-second resolution as the MDL (**Table S6**). In addition, we set all negative sensor measurements as zero, and used background subtracted $CO_2$, $CH_4$, and $C_2H_6$ based on daily minimum level. All concentrations were also winsorized at the 5th and 95th percentiles for each pollutant separately.

We tested NMF models with 2-6 factors and selected the optimal solution based on the maximum individual column mean (IM) and standard deviation (IS) of the scaled residuals [5, 6]. As is shown in **Figure S9**, IM significantly drops when the number of factors is 4, whereas IS significantly drops when the number of factors is 3. We checked both 3-factor and 4-factor NMF model results, and found that 3-factor model is more interpretable. Finally, 3-factor NMF model was used.

#### S3.2 Factor interpretation

##### Factor 1: Traffic emissions

Factor 1 may represent traffic-related emissions. Based on the factor profile shown in **Figure S10**, factor 1 contributed to most of BC, NO, $NO_2$, CO, and background-subtracted $CO_2$, which were all indicators of fresh traffic emissions [7, 8]. The contribution of factor 1 to $PM_{2.5}$ may additionally represent the effect of some aged particles from traffic-related sources. The spatiotemporal patterns of factor contributions shown in **Figure S11** further supported the interpretation of factor 1 as traffic emissions. **Figure S11** (*a*) shows the annual average factor contribution across our study region, which was substantially higher along the major highways. While keeping stable along the highways across four seasons, the contributions of factor 1 were slightly higher in those local neighborhoods during winter (**Figure S11** (*b*)), probably due to the stagnant air and cold start of the vehicles [9, 10]. In addition, the contributions of factor 1 were significantly higher in rush hours than non-rush and evening hours (**Figure S11** (*c*)). All the above evidence suggests that factor 1 was likely emissions from traffic.

#### Factor 2: Photochemical regional background

Factor 2 was considered as the photochemical regional background. This factor was abundant in ozone based on the factor profile in **Figure S10**, which is a strong indicator of the photochemical reactions in atmospheric chemistry. This was further validated by the factor contributions in **Figure S12**. This factor contribution did not show very large spatial variation, suggesting that it is more likely a regional background factor. The contribution was slightly higher when it was farther away from the major highways, consistent with reduced near-road ozone titration by fresh NO emissions and the increasing influence of regionally transported photochemical ozone. The seasonal pattern also showed higher factor contributions during summer, when higher temperature and stronger solar radiation could substantially promote atmospheric photochemical reactions [11, 12]. The diurnal pattern, with higher factor contributions during non-rush daytime hours than during rush and nighttime hours, was also consistent with enhanced ozone production under strong daytime photochemistry, reduced by fresh NO emissions during rush hours through ozone titration, and minimal photochemical ozone formation at night in the absence of sunlight.

#### Factor 3: Fossil fuel system emissions

Factor 3 may be associated with fossil fuel system emissions, such as natural gas leakage from distribution infrastructure and end-use fugitive emissions. **Figure S10** tells that factor 3 was dominated by methane and ethane. One previous study provided an inventory of spatially disaggregated anthropogenic methane emissions in 2020 for New York State at 100 m horizontal resolution, including emissions from agriculture, fossil fuel systems, solid waste, wastewater, and other sources, and found that fossil fuel systems accounted for a large proportion of methane emissions around New York City metropolitan areas [13]. **Figure S13** (*a*) illustrates that higher contributions were observed in local roads on an annual basis, reflecting widespread natural gas distribution pipelines and service connections beneath residential streets, where fugitive emissions from distribution infrastructure and end-use systems are more prevalent than along major highways. Contributions were higher during summer and fall, potentially reflecting temperature-dependent fugitive emissions and enhanced regional mixing. The diurnal pattern, with higher contributions during rush and nighttime periods than during non-rush daytime hours, was more likely driven by shallower boundary layer conditions than by substantial diurnal changes in natural gas emissions.

### Tables

**Table S1.** Temporal weights for 20 temporal strata across one year.

| **Strata** | | **Definition** | **Weight** |
| --- | --- | --- | --- |
| ***Seasonal weights*** | | | |
| Spring | | March – May | 1/4 |
| Summer | | June – August | 1/4 |
| Fall | | September – November | 1/4 |
| Winter | | December – February | 1/4 |
| ***Within-season weights*** | | | |
| Weekday | Rush hours | 6-9 am, 4-7 pm | 5/7 * 8/24 |
| | Non-rush hours | 10 am – 3 pm | 5/7 * 6/24 |
| | Evening hours | 0-5 am, 8-11 pm | 5/7 * 10/24 |
| Weekend | Daytime hours | 6 am – 7 pm | 2/7 * 14/24 |
| | Evening hours | 0-5 am, 8-11 pm | 2/7 * 10/24 |

**Table S2.** Exposure-response functions of $PM_{2.5}$ and $NO_2$ used in this study.

| Pollutant | Outcome | Age | Metric | Estimate | SE or 95% CI | Unit | Data source |
| --- | --- | --- | --- | --- | --- | --- | --- |
| $PM_{2.5}$ | All-cause mortality | 18+ | Beta | 0.01133 | 0.0016 | 1 $\mu g/m^3$ | COBRA [14, 15] |
| $PM_{2.5}$ | Incidence, stroke | 65+ | Beta | 0.00343 | 0.001265 | 1 $\mu g/m^3$ | COBRA [15, 16] |
| $PM_{2.5}$ | Incidence, lung cancer | 30+ | Beta | 0.037844 | 0.013121 | 1 $\mu g/m^3$ | COBRA [15, 17] |
| $PM_{2.5}$ | Incidence, asthma | 0~17 | Beta | 0.043672 | 0.000885 | 1 $\mu g/m^3$ | COBRA [15, 18] |
| $NO_2$ | All-cause mortality | 16+ | HR | 1.045 | 1.037-1.052 | 8.1 ppb | Crouse et al. [19] |
| $NO_2$ | Incidence, lung cancer | 50+ | RR | 1.02 | 1.00-1.04 | 10.4 ppb | Fisher et al. [20] |
| $NO_2$ | Incidence, asthma | 0~17 | RR | 1.082 | 1.010-1.160 | 5 ppb | GBD 2023 [21] |

**Table S3.** Baseline mortality and incidence data used in this study.

| Outcome | Age | Location | Time | Count | Population | Rate (per 100,000) | Data source |
| --- | --- | --- | --- | --- | --- | --- | --- |
| All-cause mortality | 18+ | Westchester County | 2022 | 7,568 | 783,530 | 965.88 | CDC Wonder [22] |
| | | | 2023 | 7,176 | 782,937 | 916.55 | CDC Wonder [22] |
| Incidence, stroke | 65+ | New York State | 2022 | 18,262 | 3,549,564 | 514.49 | GBD 2023 [21] |
| | | | 2023 | 18,044 | 3,658,119 | 493.27 | GBD 2023 [21] |
| Incidence, lung cancer | 50+ | New York State | 2022 | 10,379 | 7,529,968 | 137.83 | GBD 2023 [21] |
| | | | 2023 | 10,134 | 7,586,977 | 133.57 | GBD 2023 [21] |
| Incidence, asthma | 0~20 | New York State | 2022 | 54,894 | 4,551,230 | 1,206.13 | GBD 2023 [21] |
| | | | 2023 | 56,804 | 4,504,113 | 1,261.16 | GBD 2023 [21] |

**Note:** To keep consistent for the results between $PM_{2.5}$ and $NO_2$, the all-cause mortality risk was calculated for population over 18 years old, and the lung cancer incidence risk was calculated for population over 50 years old. In addition, based on the age groups in GBD database, we calculated the asthma incidence risk for population aged 0-20.

**Table S4.** Total traffic-related emissions in Westchester County, NY in 2023 output from U.S. EPA MOVES.

| **Fuel** | **VMT ($10^6$ miles)** | **Total emission mass (ton)** | | | | **Emission factor ($\times 10^{-3}$ g/mile)** | | | |
| --- | --- | --- | --- | --- | --- | --- | --- | --- | --- |
| | | **$NO_2$** | **$PM_{2.5}$ exhaust** | **$PM_{2.5}$ brake wear** | **$PM_{2.5}$ tire wear** | **$NO_2$** | **$PM_{2.5}$ exhaust** | **$PM_{2.5}$ brake wear** | **$PM_{2.5}$ tire wear** |
| Gasoline | 6310 (88.6%) | 140.80 | 34.06 | 17.30 | 8.07 | 22.31 | 5.40 | 2.74 | 1.28 |
| Diesel | 684 (9.6%) | 304.99 | 54.31 | 18.79 | 2.15 | 446.20 | 79.45 | 27.49 | 3.15 |
| Compressed natural gas (CNG) | 8 (0.1%) | 1.47 | 0.11 | 0.43 | 0.02 | 183.62 | 13.48 | 53.85 | 2.42 |
| Ethanol | 15 (0.2%) | 0.18 | 0.06 | 0.04 | 0.02 | 11.95 | 4.14 | 2.73 | 1.27 |
| Electric | 106 (1.5%) | 0.00 | 0.00 | 0.09 | 0.14 | 0.00 | 0.00 | 0.81 | 1.29 |

**Table S5.** Schematic for the two-dimensional Monte Carlo approach.

| **E-R function** | **Bootstrap** | **BG 1** | **BG 2** | **……** | **BG N** | **RR average** | **PAF** | **Health risk** |
| --- | --- | --- | --- | --- | --- | --- | --- | --- |
| $RR^{(1)}(\cdot)$ | $\mathbf{C}^{(1)}$ | $RR^{(1)}(C_1^{(1)})$ | $RR^{(1)}(C_2^{(1)})$ | …… | $RR^{(1)}(C_N^{(1)})$ | $RR_{avg}^{(1)}$ | $PAF^{(1)}=1-1/RR_{avg}^{(1)}$ | $PAF^{(1)} \times y_{baseline}$ |
| $RR^{(2)}(\cdot)$ | $\mathbf{C}^{(2)}$ | $RR^{(2)}(C_1^{(2)})$ | $RR^{(2)}(C_2^{(2)})$ | …… | $RR^{(2)}(C_N^{(2)})$ | $RR_{avg}^{(2)}$ | $PAF^{(2)}=1-1/RR_{avg}^{(2)}$ | $PAF^{(2)} \times y_{baseline}$ |
| …… | …… | …… | …… | …… | …… | …… | …… | …… |
| $RR^{(B)}(\cdot)$ | $\mathbf{C}^{(B)}$ | $RR^{(B)}(C_1^{(B)})$ | $RR^{(B)}(C_1^{(B)})$ | …… | $RR^{(B)}(C_N^{(B)})$ | $RR_{avg}^{(B)}$ | $PAF^{(B)}=1-1/RR_{avg}^{(B)}$ | $PAF^{(B)} \times y_{baseline}$ |

Note: BG = Block group

**Table S6.** MDLs of nine air pollutants collected through the mobile monitoring campaign.

| Pollutant | MDL | Pollutant | MDL |
| --- | --- | --- | --- |
| $PM_{2.5}$ | 0.9 $\mu g/m^3$ | $CO_2$ | 3.3 ppm |
| BC | 0.6 $\mu g/m^3$ | Ozone | 1.8 ppb |
| $NO_2$ | 3.1 ppb | Methane | 34 ppb |
| NO | 4.0 ppb | Ethane | 2.4 ppb |
| CO | 0.026 ppm | | |

**Table S7.** Mean and 95% UI of attributable health burden of $PM_{2.5}$ and $NO_2$ across our study region during 2022-2023.

| Pollutant | Outcome | Number | Rate (per 100,000) | Percentage |
| --- | --- | --- | --- | --- |
| $PM_{2.5}$ | All-cause mortality | 145.0 (105.0 – 184.6) | 71.0 (51.4 – 90.4) | 7.6% (5.5% – 9.6%) |
| | Stroke incidence | 5.0 (1.3 – 8.7) | 12.0 (3.1 – 20.8) | 2.4% (0.6% – 4.1%) |
| | Lung cancer incidence | 29.0 (9.7 – 45.8) | 31.3 (10.4 – 49.3) | 23.0% (7.7% – 36.4%) |
| | Asthma incidence | 203.5 (196.4 – 210.8) | 318.0 (306.9 – 329.4) | 25.8% (24.9% – 26.7%) |
| $NO_2$ | All-cause mortality | 95.7 (79.5 – 111.2) | 46.9 (39.0 – 54.4) | 5.0% (4.1% – 5.8%) |
| | Lung cancer incidence | 2.3 (0.0 – 4.5) | 2.5 (0.0 – 4.9) | 1.8% (0.0% – 3.6%) |
| | Asthma incidence | 108.1 (12.0 – 195.4) | 168.9 (18.7 – 305.3) | 13.7% (1.5% – 24.8%) |

### Figures

**Figure S1.** Map of study region, including Yonkers, Mount Vernon, and New Rochelle, as well as several major highways.

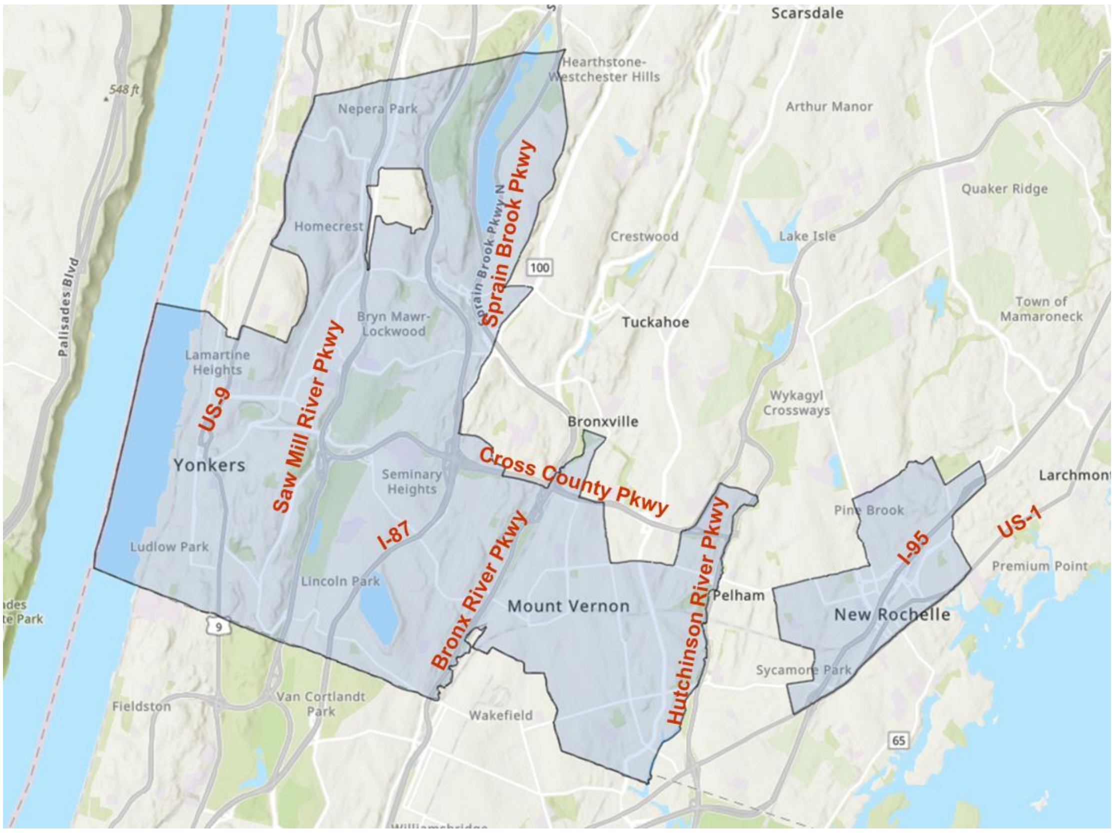

**Figure S2.** Number of 100-m road segment visits in different (A) months, (B) days of week, and (C) hours of day across the study region during the one-year mobile monitoring campaign.

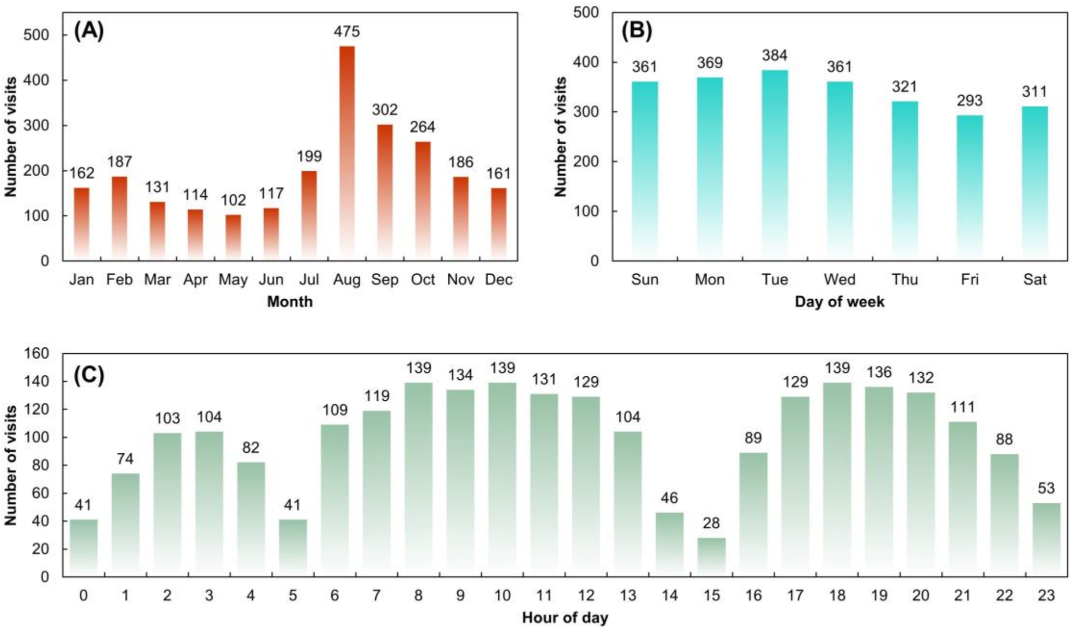

**Figure S3.** Number of 100-m road segment visits in different seasons, days of week, and hours of day for each of 70 census tracts in our study region.

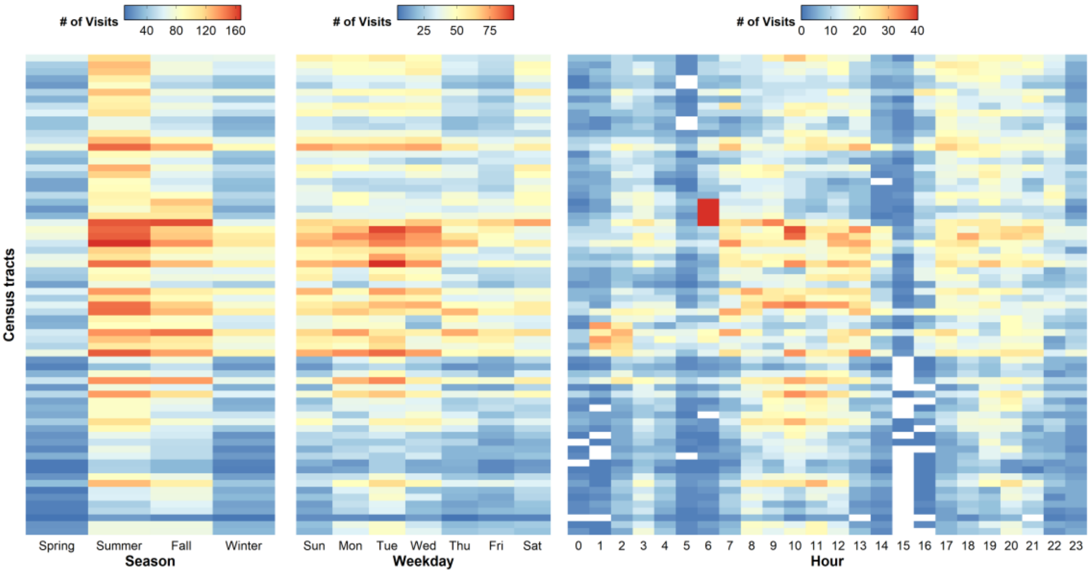

**Figure S4.** Comparison of tract-level annual averages between block-group-based approach and (A, C) GAM predictions or (B, D) road-segment-level approach. (A) and (B) are for $PM_{2.5}$, while (C) and (D) for $NO_2$.

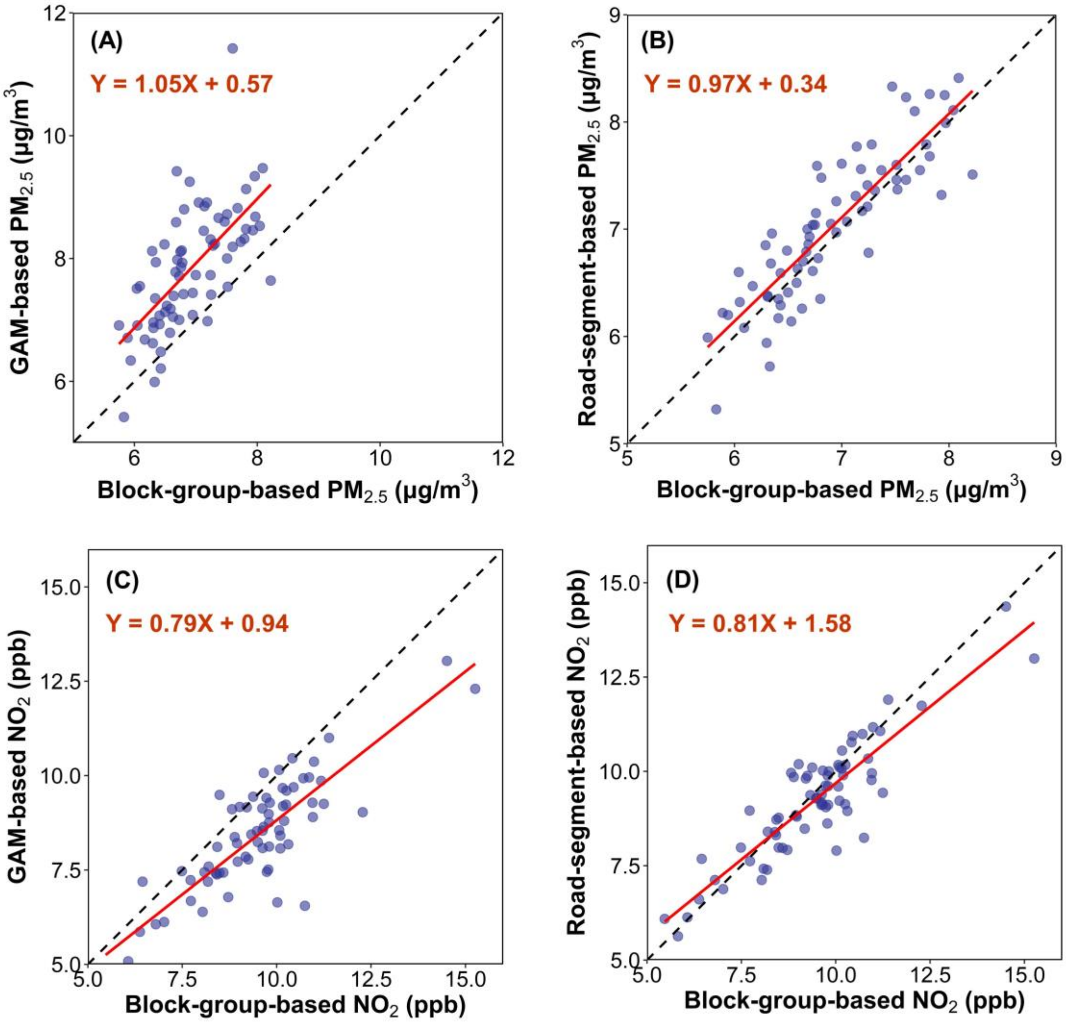

**Figure S5. Stroke incidence burden:** (*a*) Stroke incidence rate per 100,000 attributable to $PM_{2.5}$; (*b*) Top 5 census tracts with the highest avoidable stroke incidence number by reducing $PM_{2.5}$ by 20%; and (*c*) avoidable stroke incidence rate per 100,000 across the whole study region due to different $PM_{2.5}$ reduction percentages.

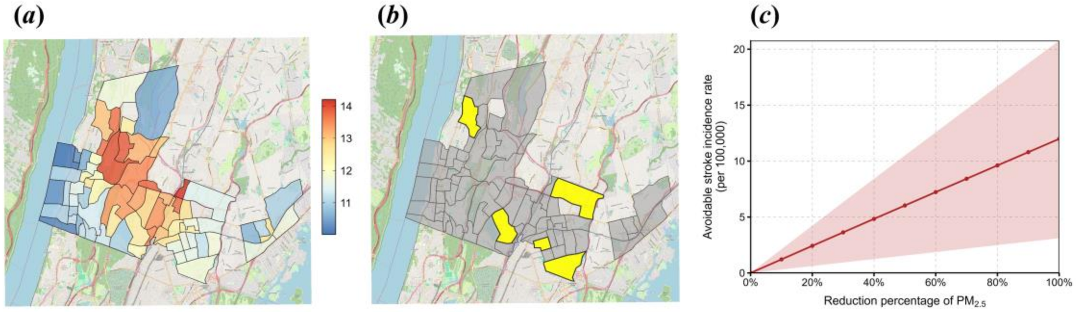

**Figure S6. Lung cancer incidence burden:** Lung cancer incidence rate per 100,000 attributable to (*a*) $PM_{2.5}$ and (*b*) $NO_2$; Top 5 census tracts with the highest avoidable all-cause mortality number by reducing (*c*) $PM_{2.5}$ and (*d*) $NO_2$ by 20%; and avoidable all-cause mortality rate per 100,000 across the whole study region due to different reduction percentages of (*e*) $PM_{2.5}$ and (*f*) $NO_2$.

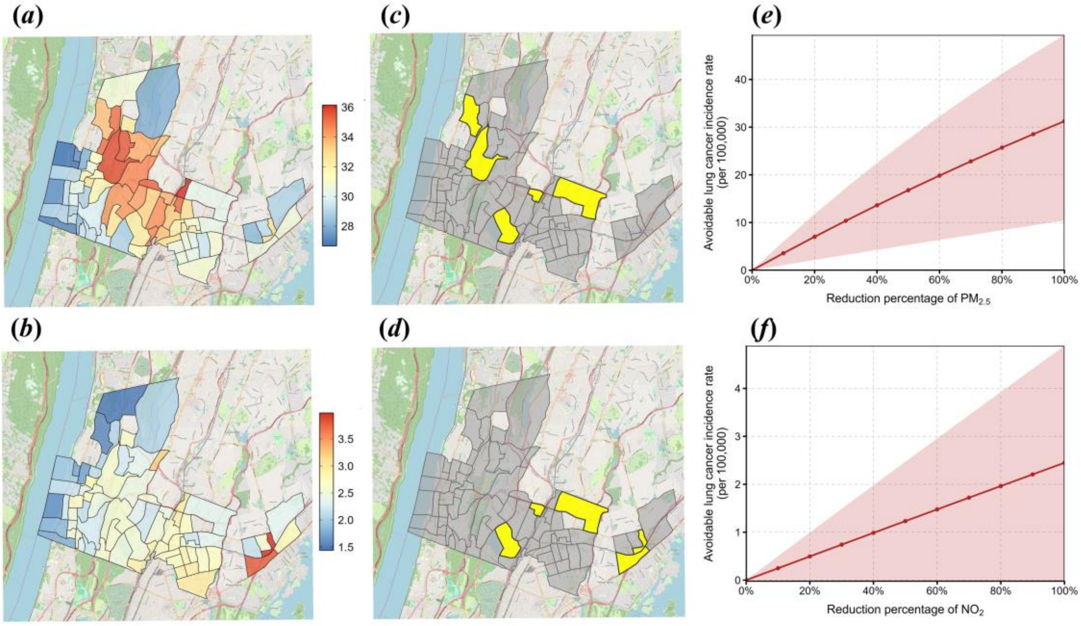

**Figure S7. Asthma incidence burden:** Asthma incidence rate per 100,000 attributable to (*a*) $PM_{2.5}$ and (*b*) $NO_2$; Top 5 census tracts with the highest avoidable all-cause mortality number by reducing (*c*) $PM_{2.5}$ and (*d*) $NO_2$ by 20%; and avoidable all-cause mortality rate per 100,000 across the whole study region due to different reduction percentages of (*e*) $PM_{2.5}$ and (*f*) $NO_2$.

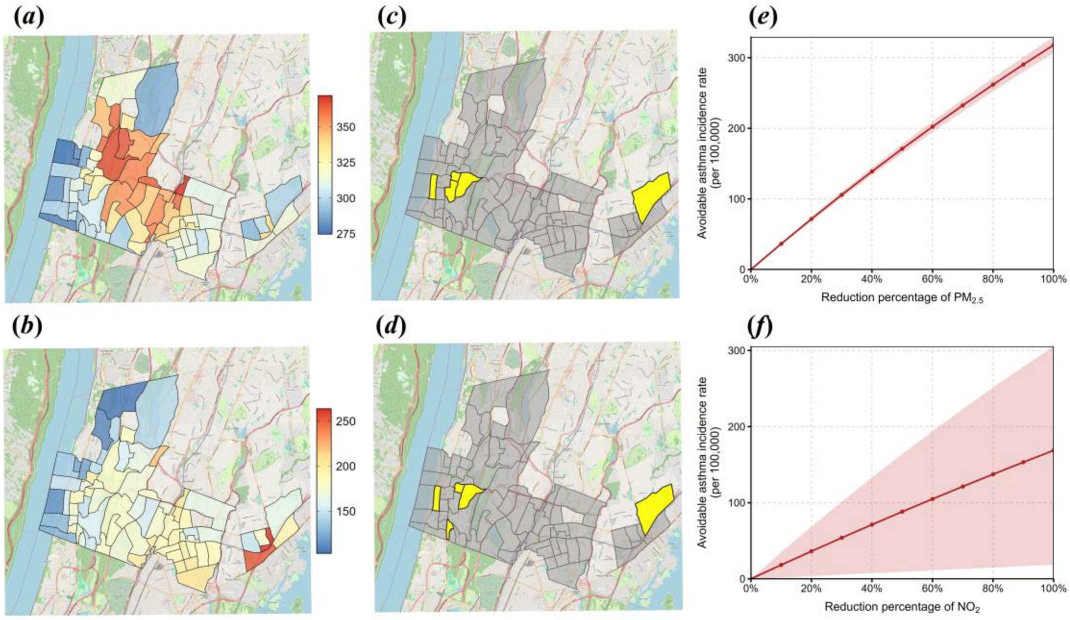

**Figure S8.** Spatial distribution of population count for (*a*) population aged over 18; (*b*) population over 50; (*c*) population over 65; and (*d*) population aged below 20.

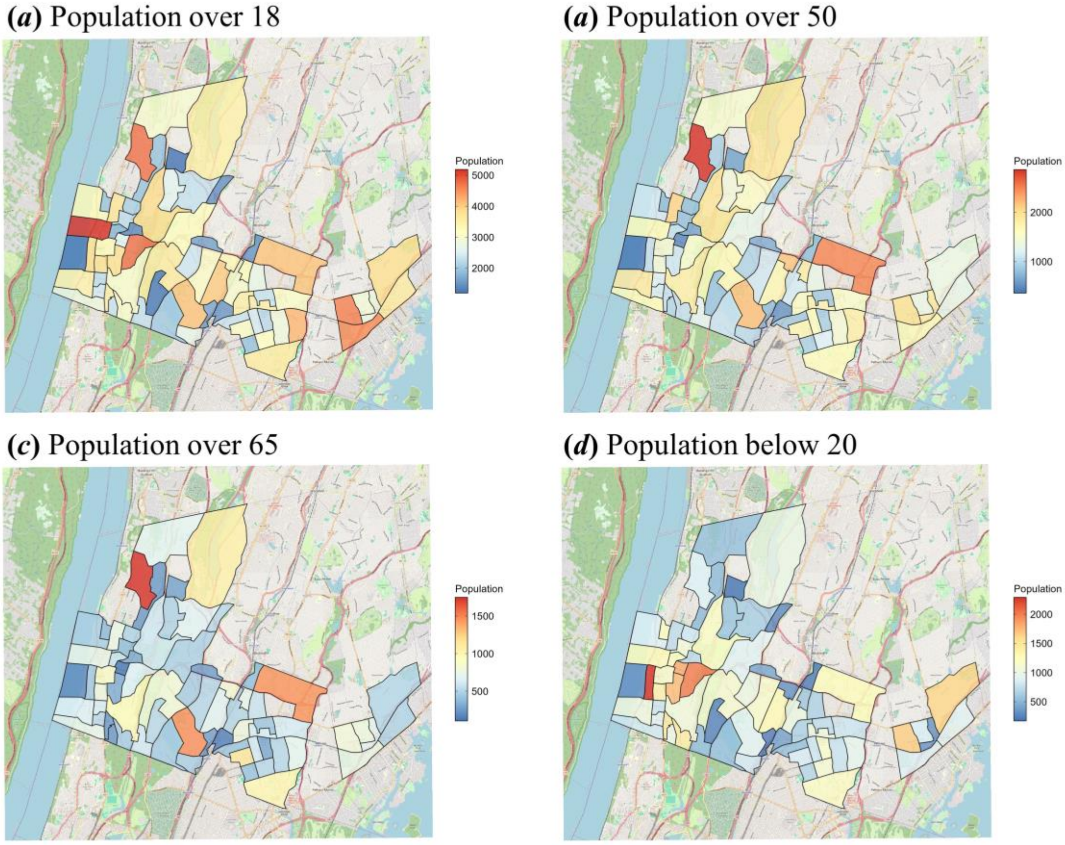

**Figure S9.** Maximum individual column mean (IM) and standard deviation (IS) of the scaled residuals for different number of factors in the weighted NMF model.

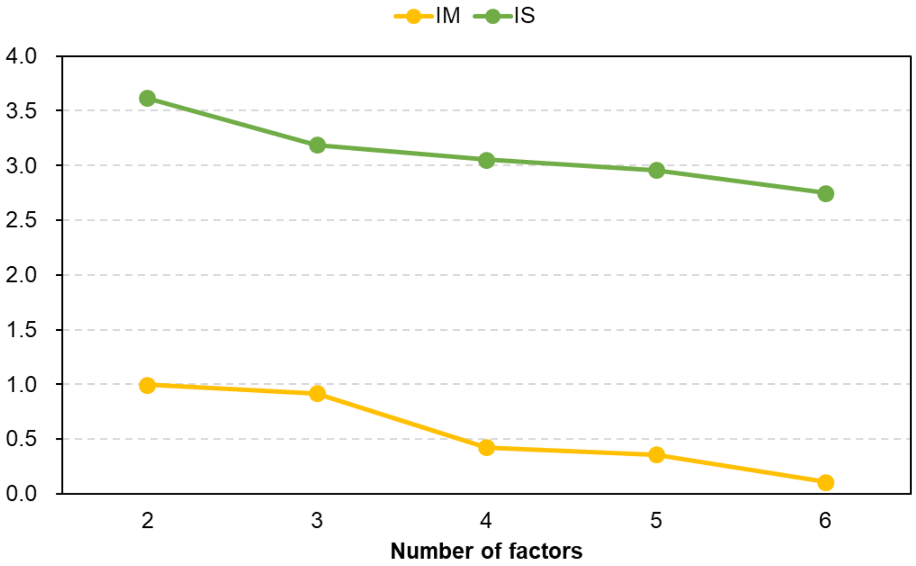

**Figure S10.** Factor profiles derived from the weighted NMF model.

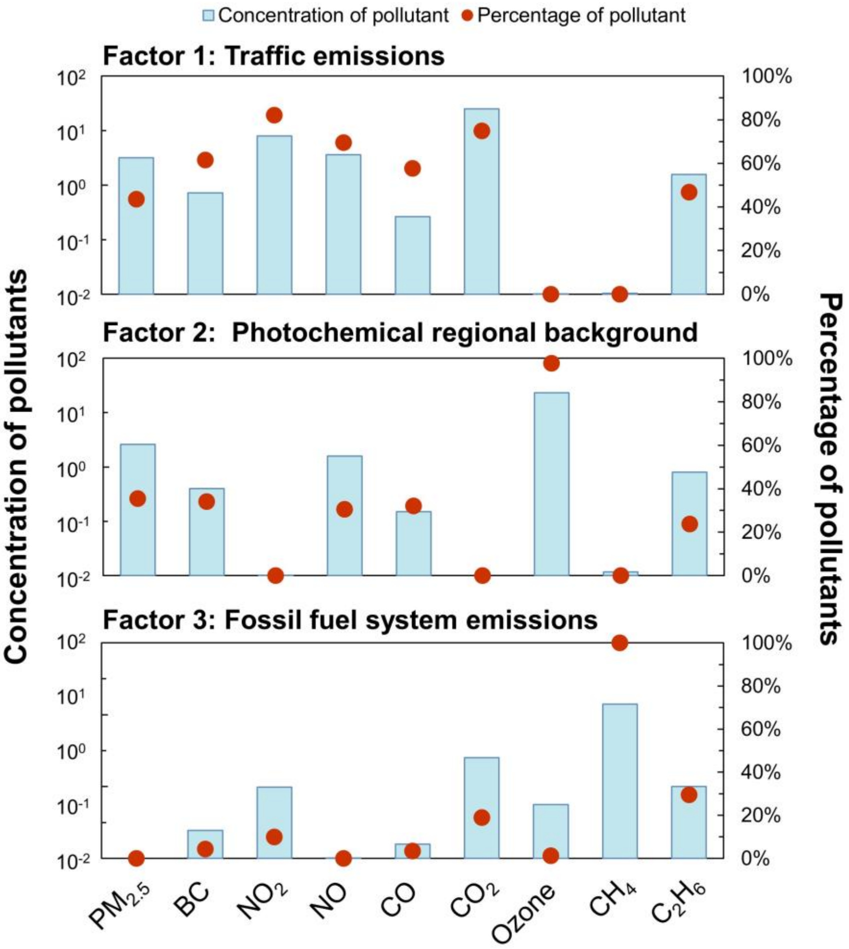

**Figure S11.** Temporally weighted average factor contribution of Factor 1 [traffic emissions] (*a*) at the annual scale, (*b*) in four different seasons, and (*c*) during different hours in a day.

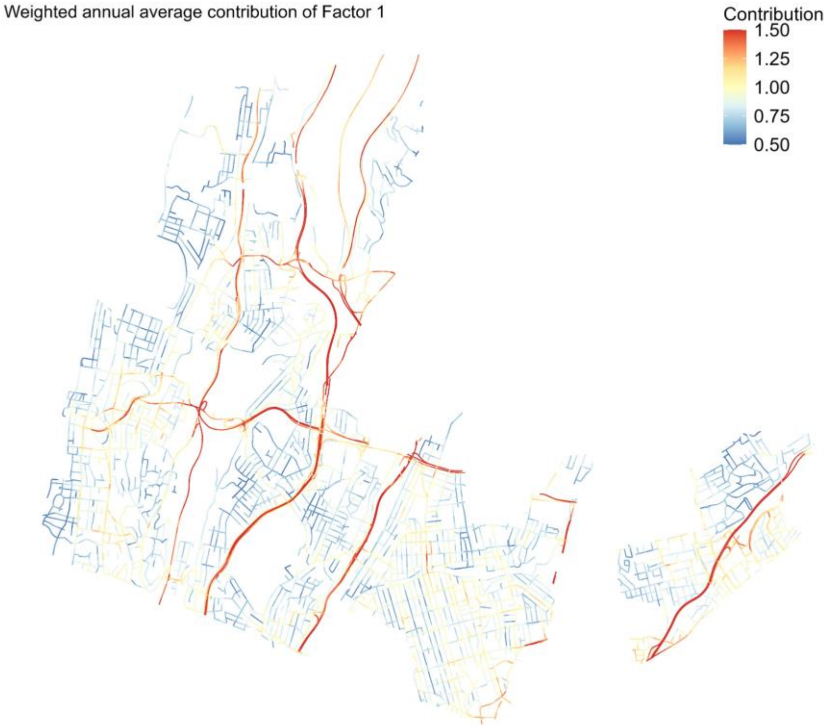


(*a*)

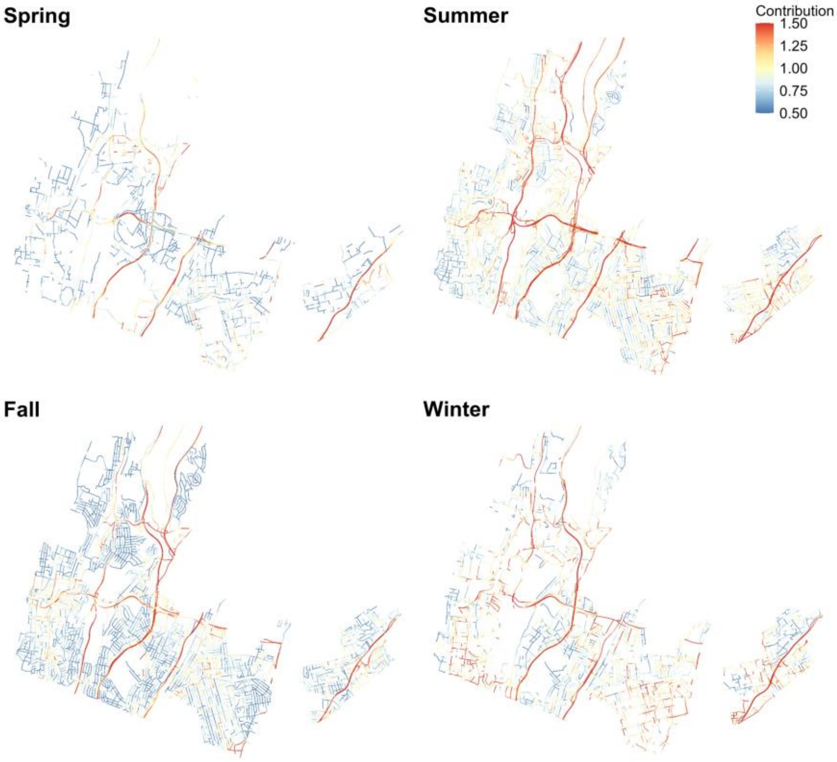


(*b*)

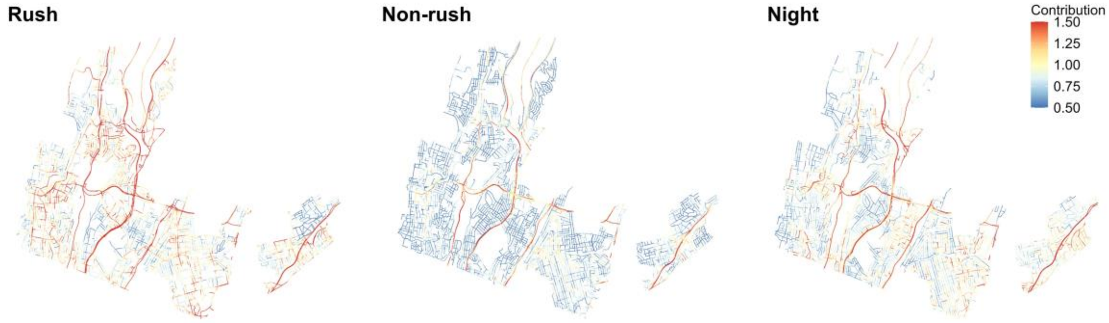


(*c*)

**Figure S12.** Temporally weighted average factor contribution of Factor 2 [photochemical regional background] (*a*) at the annual scale, (*b*) in four different seasons, and (*c*) during different hours in a day.

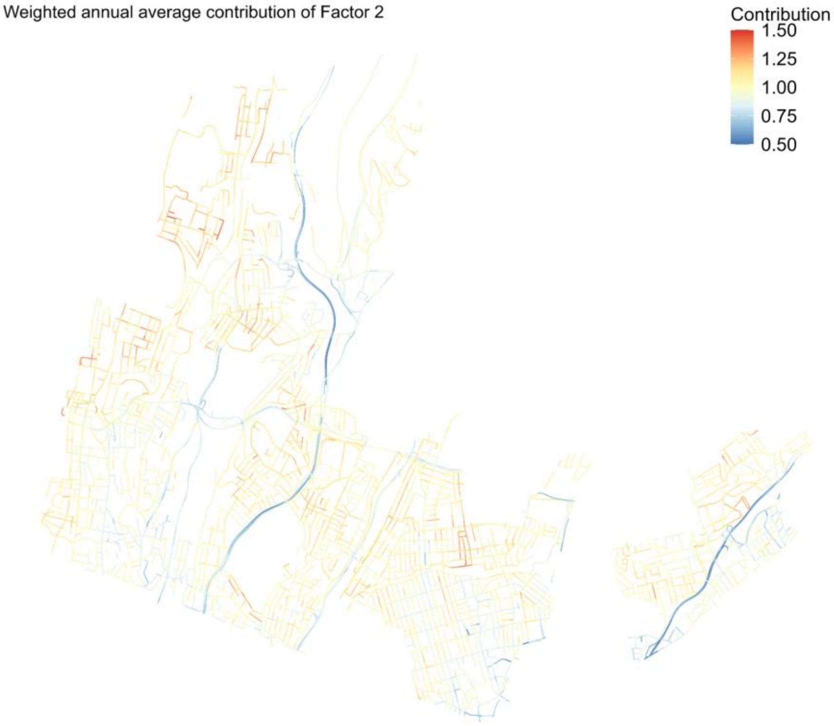


(*a*)

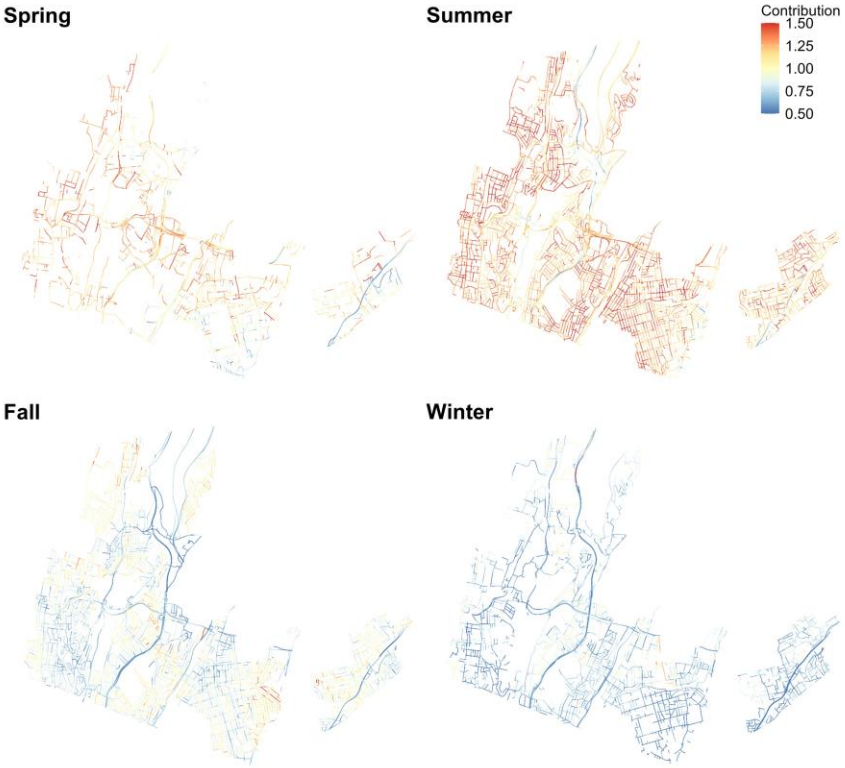

Spring
Summer
Fall
Winter
Contribution
1.50
1.25
1.00
0.75
0.50


(*b*)

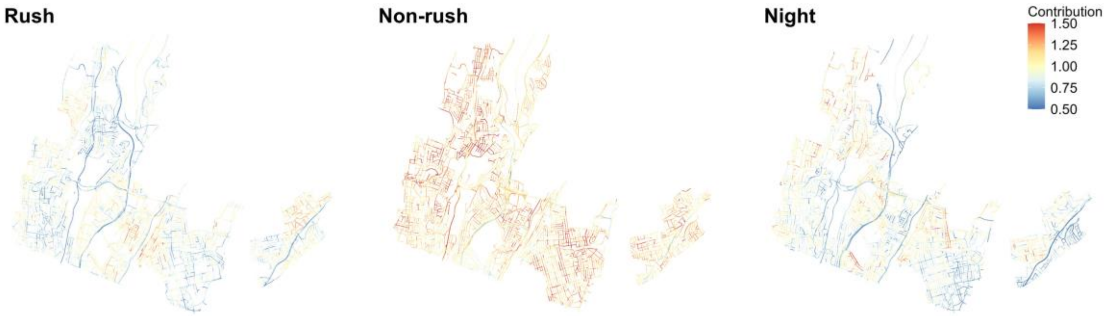

Rush
Non-rush
Night
Contribution
1.50
1.25
1.00
0.75
0.50


(*c*)

**Figure S13.** Temporally weighted average factor contribution of Factor 3 [fossil fuel system emissions] (*a*) at the annual scale, (*b*) in four different seasons, and (*c*) during different hours in a day.

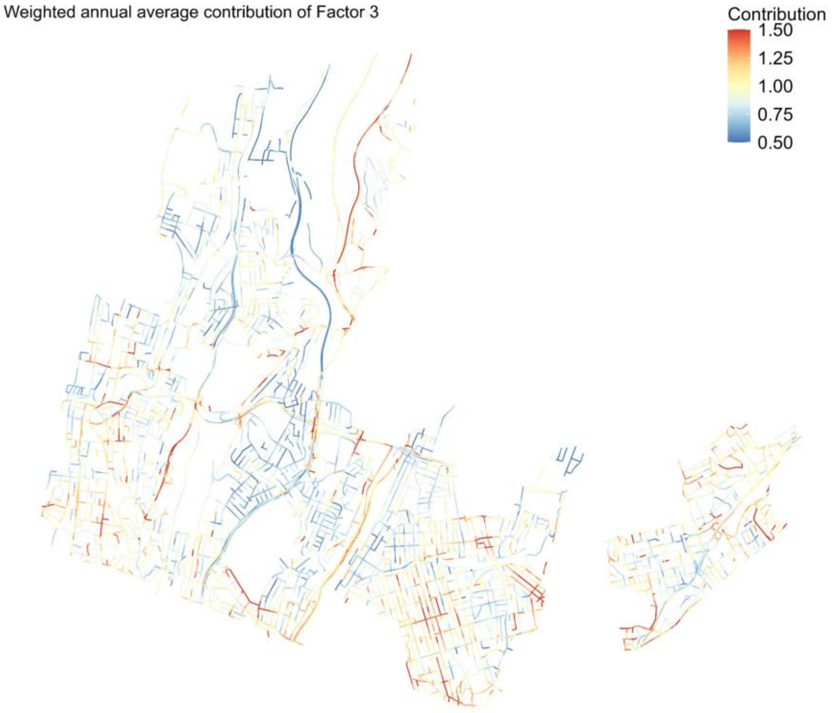


(*a*)

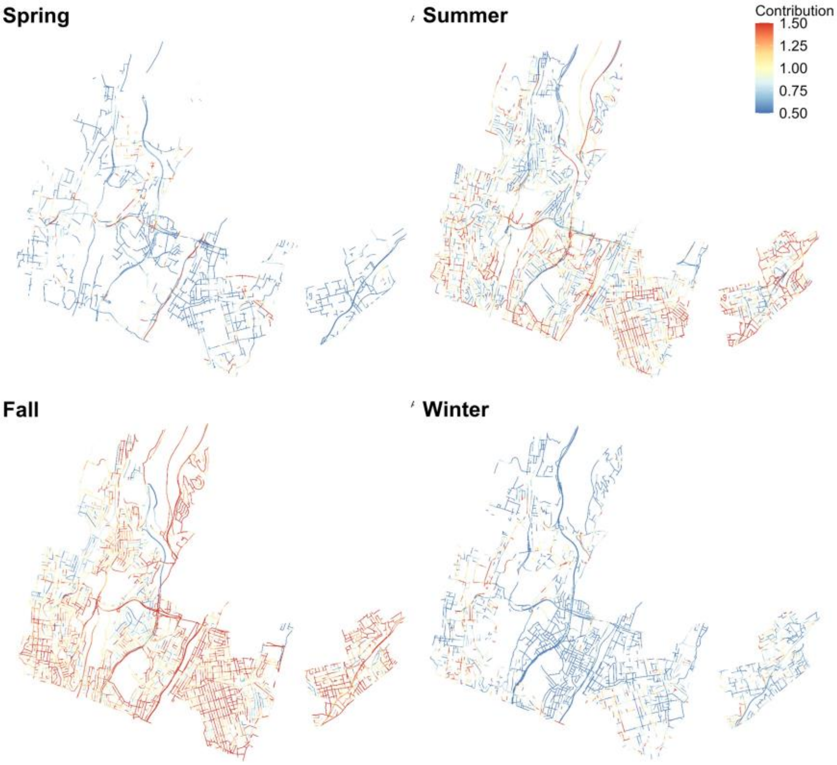


(*b*)

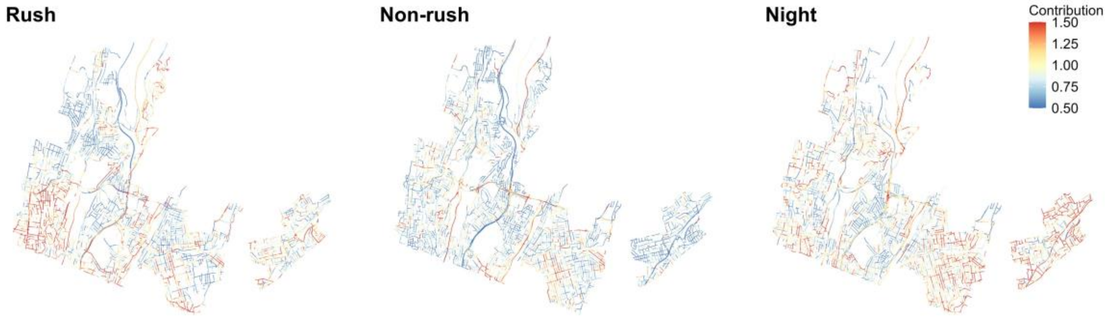


(*c*)

**Figure S14.** Health benefits of EV replacement for (*a*) $PM_{2.5}$ and stroke incidence, (*b*) $PM_{2.5}$ and lung cancer incidence, (*c*) $PM_{2.5}$ and asthma incidence, (*d*) $NO_2$ and lung cancer incidence, and (*e*) $NO_2$ and asthma incidence.

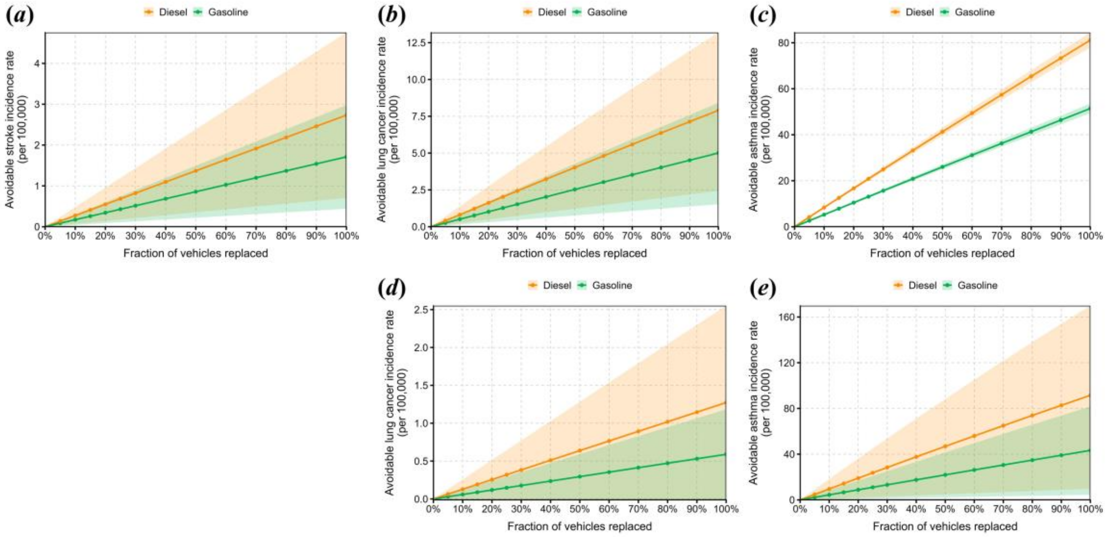

**Figure S15.** Health benefits of low emission zone for (*a*) $PM_{2.5}$ and stroke incidence, (*b*) $PM_{2.5}$ and lung cancer incidence, (*c*) $PM_{2.5}$ and asthma incidence, (*d*) $NO_2$ and lung cancer incidence, and (*e*) $NO_2$ and asthma incidence.

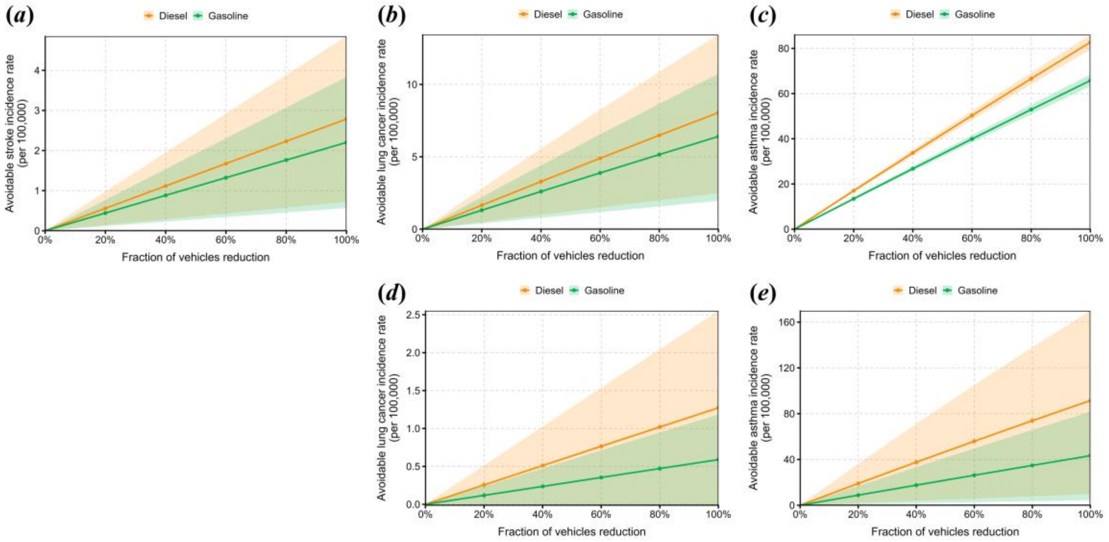

21. GBD 2023 Disease and Injury and Risk Factor Collaborators, Burden of 375 diseases and injuries, risk-attributable burden of 88 risk factors, and healthy life expectancy in 204 countries and territories, including 660 subnational locations, 1990-

2023: a systematic analysis for the Global Burden of Disease Study 2023. *Lancet* **2025,** *406*, (10513), 1873-1922.

22. Centers for Disease Control and Prevention (CDC) CDC WONDER Online Database. https://wonder.cdc.gov/ (March 18, 2026)
